# Genetically derived allostatic load index links brain-body regulation with accumulated physiological burden

**DOI:** 10.64898/2026.12.28.26371605

**Authors:** Tadeusz H. Wroblewski, Jaroslav Bendl, Chris Chatzinakos, Peter B. Barr, Pengfei Dong, Liting Song, John F. Fullard, Ernest J. Barthélemy, Panos Roussos, Tim B. Bigdeli

## Abstract

Chronic stress contributes substantially to lifelong health outcomes, yet the physiological burden associated with persistent stress exposure varies markedly among individuals. Allostatic load (AL) provides a framework for studying this cumulative burden, but its biological determinants remain poorly characterized. Here, we derived an allostatic load susceptibility index (ALSI) from the genetic covariance across six cardiovascular, metabolic, and inflammatory traits using genomic structural equation modeling. ALSI recapitulated the phenotypic structure of conventional AL indices. Despite being derived from predominantly peripheral cardiometabolic and inflammatory components, ALSI-associated variation demonstrated enrichment for brain tissues, with pathway-level signals implicating mitochondrial energetics, inflammatory regulation, and lipid metabolism. Cell-type-resolved chromatin analyses demonstrated enrichment for neuronal and astrocytic regulatory elements, alongside selective adrenal and hepatobiliary heritability. ALSI shared genetic architecture with neuropsychiatric, inflammatory, cerebrovascular, and aging-related traits, including post-traumatic stress disorder, insomnia, stroke, and longevity. ALSI polygenic scores were associated with blood-based AL and neuropsychiatric phenotypes, while also amplifying the positive association between perceived stress and physiological burden. Together, these findings identify a shared genetic dimension of allostatic physiology that may contribute to individual differences in resilience to chronic stress, linking central and peripheral regulatory biology to stress-related disease.

## Introduction

Stress exposure elicits coordinated biological responses that span molecular, cellular, and organismal levels, allowing for adaptation to environmental challenge ^1,2^. However, individuals exhibit markedly different psychological and physiological responses and consequences to stress ^3^, with some developing chronic illness ^4^ and neuropsychiatric disease ^5^. For example, stressful and traumatic experiences predispose individuals to post-traumatic stress disorder (PTSD) but not all exposed individuals go on to develop the disorder ^6^. Defining the biological mechanisms that contribute to these inter-individual differences remains a central challenge for understanding how environmental and experiential stressors influence brain health and disease.

Originally introduced by Sterling and Eyer (1988) ^7^, *allostasis* describes how coordinated physiological processes maintain stability in response to changing demands ^7,8^. When appropriately tuned, these evolutionarily conserved responses are protective; when repeatedly or persistently engaged, the same mediators can induce cumulative physiological burden, termed allostatic load (AL) by McEwen and Stellar (1993) ^9^. AL manifests through widespread systemic dysregulation; within the brain, hypothesized consequences of allostatic loading include structural remodeling of neural circuits ^10^ and persistent neuroinflammation ^11,12^. Elevated AL has been associated with psychiatric ^13–15^ and neurological ^16,17^ disease, cognitive impairment ^18,19^, and mortality ^20^. Yet, AL reflects interactions among environmental exposures, behavior, and intrinsic biological differences ^8^, suggesting that individuals may differ not only in the stressors they experience, but also in the underlying physiological liability through which allostatic burden is expressed.

Genetic influences have long been implicated in shaping individual differences in stress susceptibility, both through the perception of stress and the physiological processes that contribute to AL accumulation ^21,22^. However, the genetic substrates underlying susceptibility to AL, and its effects on the brain, remain poorly defined. Implications of AL for human disease have been primarily studied using AL indices (ALIs) which are composite measures derived from blood-based and anthropometric biomarkers capturing changes across neuroendocrine, immunological, cardiovascular, and metabolic physiology ^23,24^. We reasoned that because many physiological components incorporated into ALIs are themselves heritable and genetically correlated, the shared genetic architecture may represent an inherited dimension of susceptibility to adverse allostatic physiology.

Here, we extend this framework by deriving an allostatic load susceptibility index (ALSI) from cardiovascular, metabolic and inflammatory components of conventional AL indices using Genomic Structural Equation Modeling (gSEM) ^25^. We use the derived construct to resolve the cellular and regulatory organization of shared allostatic liability and test its relationship with directly measured ALI, perceived stress, and both neuropsychiatric and somatic disease phenotypes.

## Results

### ALSI construct captures shared genetic architecture across allostatic load traits

We leveraged shared genetic variation across cardiovascular, metabolic, and inflammatory biomarker traits used in conventional ALIs to derive a latent ALSI factor using gSEM (**Fig. 1A**). ALSI was first modeled using GWAS summary statistics from populations most similar to European ancestry (EUR-like; **Supplementary Note A**). The final anthropometric and biomarker traits — including systolic blood pressure (SBP), high-density lipoprotein cholesterol (HDL), triglycerides (TRG), body mass index (BMI), hemoglobin A1c (A1C), and C-reactive protein (CRP; Supplementary Table 1) — demonstrated SNP-based heritabilities (SNP-*h*^2^) ranging from 0.034 (CRP; *h*^2^ *Z* = 1.58) to 0.426 (BMI; *h*^2^ *Z* = 35.2; Supplementary Table 2). Pairwise genetic correlations (*r_g_*) ranged from -0.65 to 0.49 (**Fig. 1B**), consistent with established partial genetic overlap between traits. ALSI was modeled as a single factor construct with six indicators, which demonstrated acceptable model fit (χ^2^(7) = 11.32; AIC = 39.32; CFI = 0.998; SRMR = 0.046; **Fig. 1C** and Supplementary Table 3). The strongest factor loadings were observed for A1C (*β* = 0.71; SE = 0.02) and TRG (*β* = 0.68; SE = 0.03), while HDL demonstrated the only inverse loading (*β* = -0.62; SE = 0.02).

**Figure 1.**
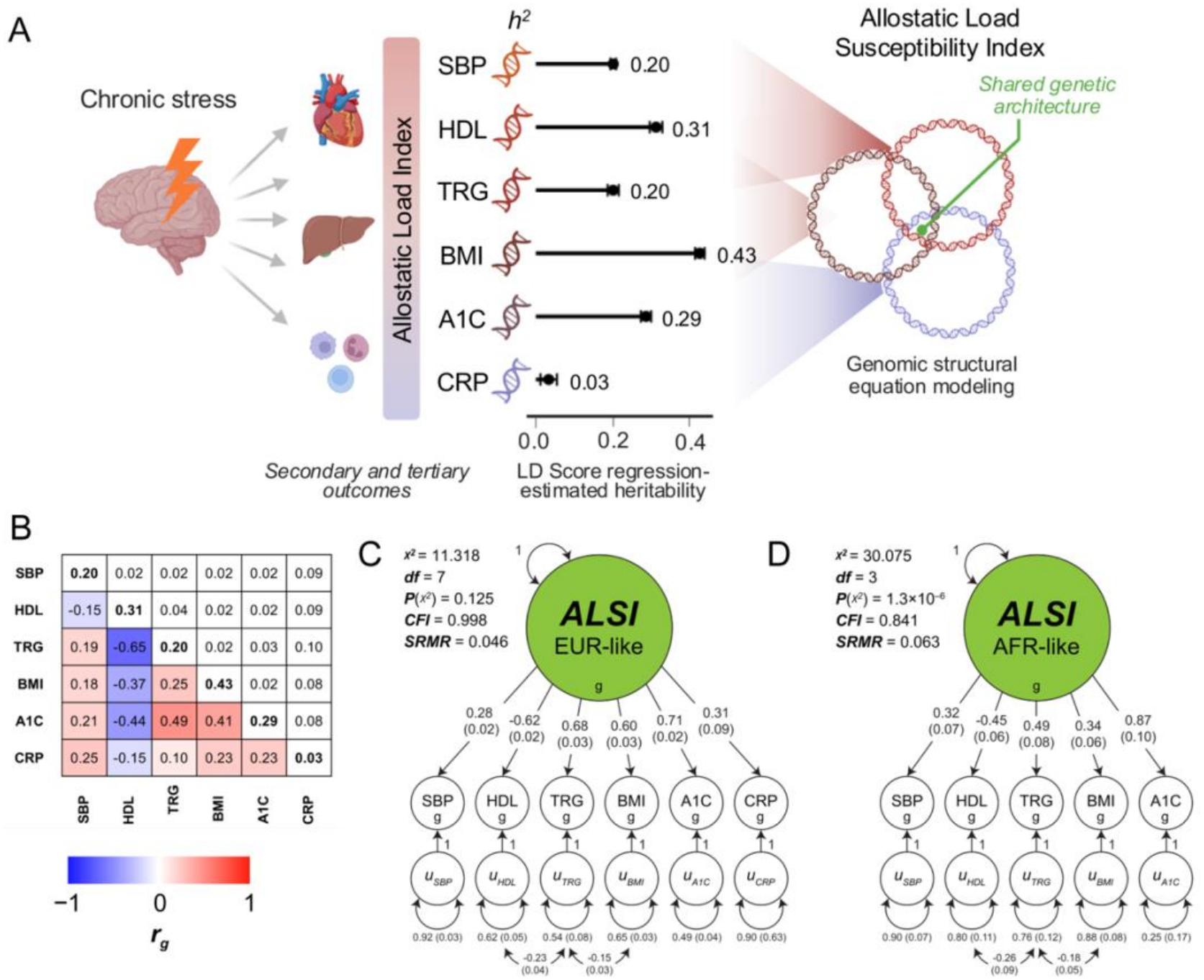
Construction and cross-ancestry characterization of the Allostatic Load Susceptibility Index (ALSI). **(A)** Conceptual diagram demonstrating ALSI derivation from cardiovascular, metabolic, and inflammatory traits commonly incorporated into blood-based allostatic load (AL) indices. SNP-based heritabilities (SNP-*h*^2^) were estimated using linkage disequilibrium (LD) score regression and are displayed for European-ancestry (EUR-like) group; error bars represent standard errors (s.e.). **(B)** Genetic correlations among the six traits included in the final EUR-like model were estimated with LD score regression. Pairwise genetic correlations (*r_g_*) are displayed below the diagonal, corresponding s.e. above the diagonal, and SNP-*h*^2^ along the diagonal. Values for the African-ancestry (AFR-like) group are reported in **Supplementary** Fig. 3. **(C)** Genomic SEM path diagrams for the final ALSI construct are displayed for the EUR-like and **(D)** AFR-like groups. Standardized factor loadings are shown on paths for each indicator trait, with corresponding s.e. in parentheses. The AFR-like model excludes C-reactive protein (CRP) because of insufficient genetic signal.

Multivariate GWAS of the primary EUR-like construct identified 166 genomic risk loci encompassing 830 independently significant SNPs using Functional Mapping and Annotation of Genome-Wide Association Studies ^26^ (FUMA; version 1.8.3) annotation (**Supplementary Fig. 1** and Supplementary Table 4). ALSI-associated loci overlapped previously reported metabolic, cardiovascular, and inflammatory traits, while 50.6% (84/166 loci) overlapped previously reported brain-related associations, including neuropsychiatric disorders, neuroimaging phenotypes, and neurodegenerative disease (NHGRI-EBI GWAS catalog ^27^; version e0_r2022-11-29). To determine whether loci were disproportionately affected by individual component traits, we performed SNP-level heterogeneity testing (*Q_SNP_*), which revealed only eight loci (4.8%) under the most conservative threshold (Bonferroni *Q_SNP_ p* < 0.05/166), while the majority (158/166) of loci showed no significant evidence of component-specific heterogeneity. Furthermore, leave-one-trait-out (LOTO) analyses demonstrated strong genetic correlations with the complete construct (*r_g_* = 0.91-1.00; **Supplementary Fig. 2**), indicating that genome-wide architecture was robust to exclusion of individual component traits.

We then evaluated whether key features of the latent architecture could be recapitulated across ancestries by modeling ALSI using GWAS summary statistics from populations most similar to African ancestry (AFR-like). Insufficient genetic signal for CRP (SNP-*h*^2^ = 0.012; *h*^2^ *Z* = 0.55) resulted in estimation instability, so CRP was excluded from the final model. The SNP-*h*^2^ (Supplementary Table 2) and *r_g_* (Supplementary Fig. 3) among the remaining indicators were directionally consistent but generally attenuated. In the resulting five-indicator AFR-like model, factor loadings were broadly consistent with the primary EUR-like model, with A1C (*β* = 0.87; SE = 0.10) and TRG (*β* = 0.49; SE = 0.08) again demonstrating the strongest positive loadings, while HDL retained inverse loading (*β* = -0.45; SE = 0.06). Overall model fit was worse (*χ*^2^(3) = 30.08; AIC = 54.08; CFI = 0.841; SRMR = 0.063) compared to the EUR-like model (**Fig. 1D** and Supplementary Table 3). The AFR-like multivariate GWAS identified 34 genomic risk loci across 123 independently significant SNPs (**Supplementary Fig. 4** and Supplementary Table 5). While cross-ancestry inference was constrained by lower statistical power in AFR-like component trait GWASs, 85.3% of the 830 independently significant SNPs from the primary EUR-like model showed concordant effect directions in the AFR-like GWAS (Spearman *ρ* = 0.67; *p* < 2.2×10^−16^; **Supplementary Fig. 5**).

### ALSI-associated signal is enriched in brain tissues and converge on metabolic, mitochondrial, and inflammatory processes

Given that allostatic dysfunction reflects multi-organ dysregulation orchestrated by brain-regulated stress response centers ^21,28^, we next examined ALSI signal tissue specificity in the EUR-like model. MAGMA gene-property analysis across 54 Genotype-Tissue Expression (GTEx; version 8) tissues demonstrated selective enrichment across multiple brain tissues (**Fig. 2A** and Supplementary Table 6), with the strongest signals in cerebellum (*p* = 3.1×10^−10^), cerebellar hemisphere (*p* = 6.1×10^−10^), cortex (*p* = 4.1×10^−5^), frontal cortex (*p* = 6.7×10^−5^), and anterior cingulate cortex (*p* = 3.7×10^−4^; Bonferroni *p* < 0.05/54).

**Figure 2.**
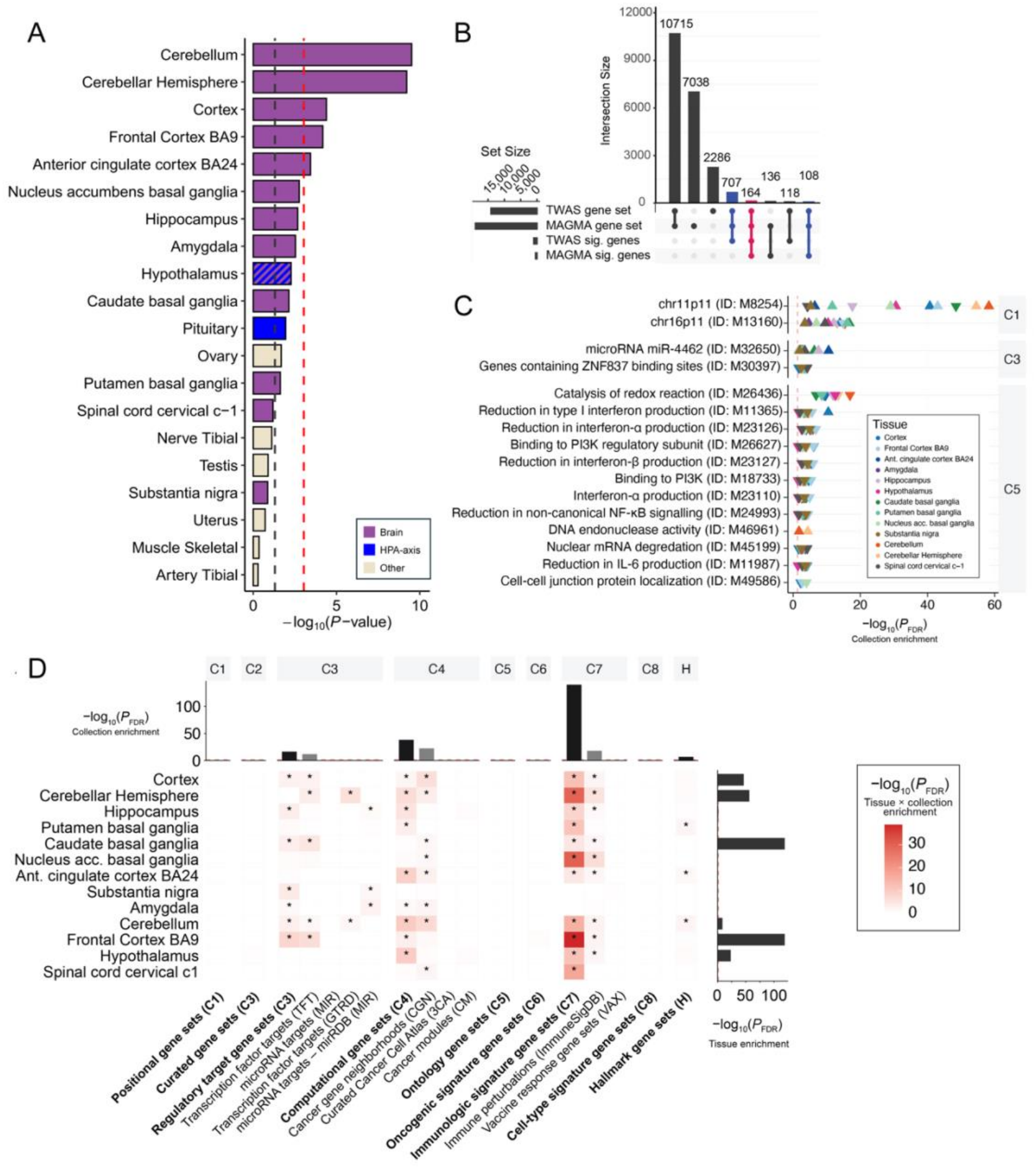
Biological annotation of the ALSI construct. **(A)** Tissue enrichment for average per-tissue expression across 54 GTEx tissues using MAGMA gene-property analysis. Red and black dashed lines denote Bonferroni-corrected (*p* < 0.05/54) and nominal (*p* < 0.05) significance thresholds, respectively. **(B)** UpSet plot showing the intersection of genes identified by JEPEGMIX3-P TWAS and MAGMA. Set sizes denote the total number of genes in each gene set and the number of significant genes. Prioritized genes (pink) were significant in at least one central nervous system (CNS) GTEx tissue by JEPEGMIX3-P and were also identified by MAGMA. **(C)** Selection of gene-set enriched pathways that are significant across all brain tissues with available models, grouped by MSigDB collection (Supplementary Table 11). Each point represents the tissue-specific enrichment within each pathway. The red line denotes significance threshold (FDR *p* < 0.05). **(D)** Enrichment of MSigDB gene-set collections and subcollections across 13 GTEx CNS tissues. Aggregate gene-set collection and tissue enrichments are displayed by the bars above and to the right, respectively; the heatmap displays tissue-by-collection enrichment. Presented results are from the EUR-like model.

We next resolved gene-level associations using two complementary approaches: JEPEGMIX3-P ^29,30^ across the 13 GTEx (version 8) central nervous system (CNS) tissues and gene-based association testing with MAGMA. JEPEGMIX3-P identified 989 genes (FDR *p* < 0.05; **Supplementary Fig. 6** and Supplementary Table 7) whereas MAGMA identified 408 genes (Bonferroni *p* < 0.05/18,946; Supplementary Table 8). The intersection of these approaches identified a prioritized set of 164 genes (**Fig. 2B**). Of the genes identified in TWAS, 167 (16.9%) were significant across all CNS tissues with available models, while an additional 212 (21.4%) were significant across all but one available tissue. Prioritized signals (Supplementary Table 9) included genes implicated in lipid and metabolic regulation (*CETP, FADS1,* and *NR1H3*); involved in mitochondrial homeostasis (*NDUFS3* and *MTCH2*); linked to cellular stress and inflammatory regulation (*MADD*, *PSMC3*, and *C1QTNF4*); and associated with neural function and neurodegenerative biology (*TMEM106B, NEGR1*, and *LRP4*). Moreover, tissue-level enrichment of JEPEGMIX3-P associations further supported MAGMA results, with significant enrichment observed in cerebellum (*p* = 1.7×10^−4^; Bonferroni *p* < 0.05/13; Supplementary Table 10).

Pathway-level analyses across Molecular Signatures Database (MSigDB) gene sets demonstrated prominent enrichment of the cytogenetic regions chr11p11 and chr16p11 (**Fig. 2C** and Supplementary Table 11) — two regions previously implicated in shared metabolic ^31,32^ and psychiatric ^33^ trait architecture. Among functional gene sets, ubiquitous enrichment was observed for regulation of type-I interferon and interleukin-6; oxidation-reduction processes; NF-κB regulation; and PI3K binding. The most significant tissue-specific signals included neural apoptosis pathways in the hippocampus and frontal cortex, tumor necrosis factor receptor 1 (*TNFR1*) signaling in the cerebellum, and lipid and sterol homeostasis across sub-cortical regions (**Supplementary Fig. 7**).

Across broader gene-set collections, significant enrichment was observed across immunological (C7 FDR *p* = 1.14×10^−140^), gene regulatory (C3 FDR *p* = 6.05×10^−17^ and C4 FDR *p* = 6.12×10^−39^), and hallmark biological (H FDR *p* = 1.75×10^−7^) processes (**Fig. 2D** and Supplementary Table 12). At the subcollection level, the strongest signals arose from immune perturbation (C7:ImmuneSigDB^34^ FDR *p* = 1.40×10^−18^) and transcriptional regulation (C3:TFT^35^ FDR *p* = 2.22×10^−12^; C4:CGN^36^ FDR *p* = 5.33×10^−23^). Immune perturbation signatures demonstrated the broadest tissue distribution, with significant enrichment across 9 of 13 brain tissues. In contrast, hallmark biological processes demonstrated tissue-specific enrichment in the anterior cingulate cortex (FDR *p* = 0.017), cerebellum (FDR *p* = 0.005), and putamen (FDR *p* = 0.008).

### Localization of ALSI heritability to cortical, adrenal and hepatobiliary regulatory programs

To localize the common-variant genetic signal underlying ALSI, we then applied stratified LD score regression (S-LDSC) to cell-type-resolved open-chromatin annotations from brain ^37^ and whole-body atlases ^38^. In the cortex, ALSI heritability localized predominantly to neuronal and astrocytic regulatory elements, with significant enrichment in all tested populations of excitatory neurons, all but one population of inhibitory neurons, and astrocytes (FDR *p* < 0.05; **Fig. 3A** and Supplementary Table 13). In contrast, none of the oligodendrocytes, oligodendrocyte precursor cells, microglia, vascular, and immune populations was significantly enriched. In the whole-body atlas, significant enrichment was restricted to a small set of developmentally related cell types: fetal cholangiocytes (FDR *p* = 0.044), fetal hepatoblasts (FDR *p* = 0.028), and fetal adrenal-cortical cells (FDR *p* = 0.0098; **Fig. 3B** and Supplementary Table 14). No other peripheral cell types were significantly enriched after correction for multiple comparisons.

**Figure 3.**
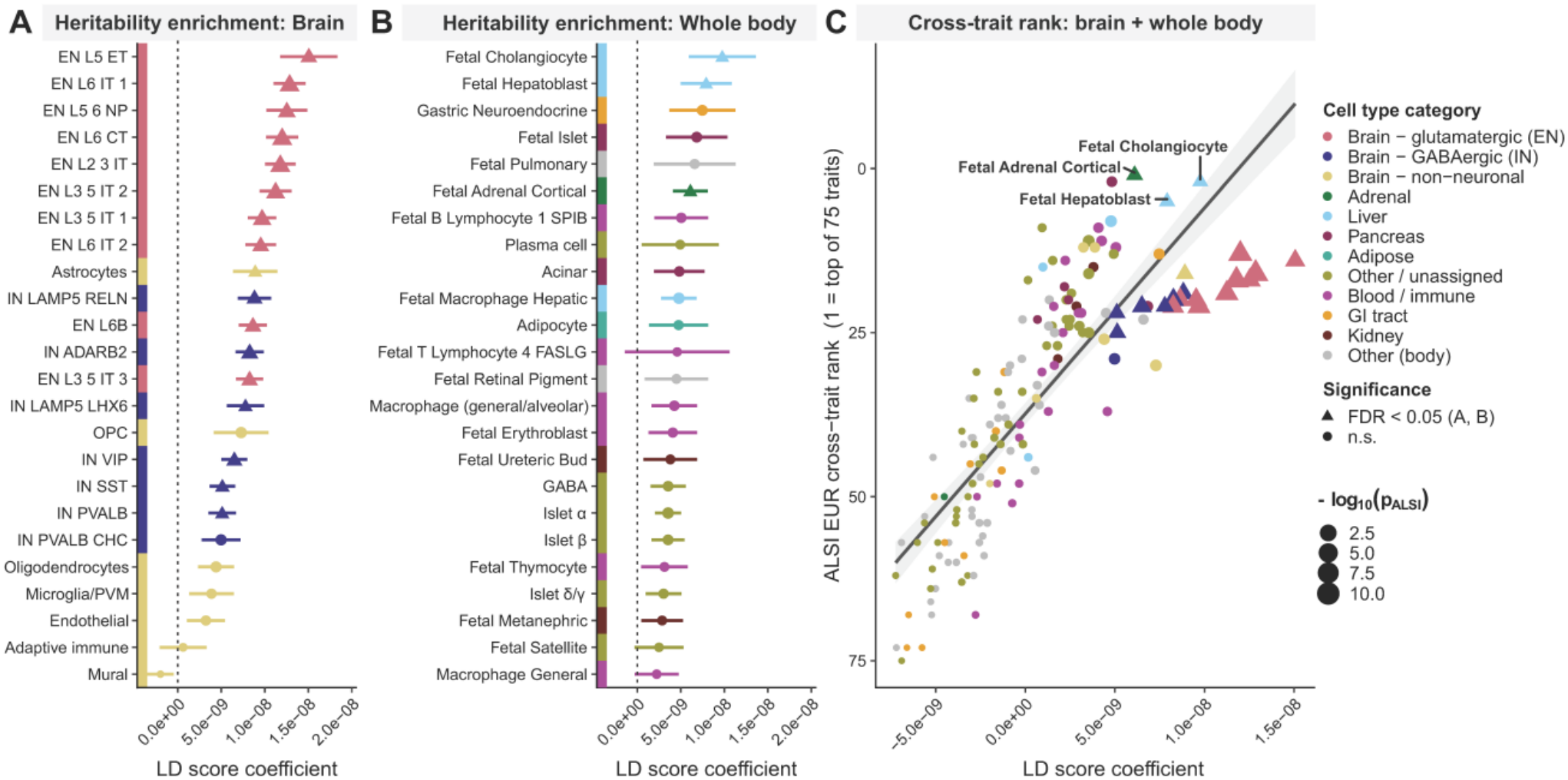
ALSI common-variant heritability is enriched in cortical neurons and astrocytes and in fetal hepatobiliary and adrenal-cortical cells. **(A,B)** Enrichment of ALSI SNP-based heritability in genomic regions of open chromatin in brain- (A) and major body-cell types (B) using an S-LDSC approach. S-LDSC regression coefficients were normalized by genome-wide mean per-SNP heritability to facilitate comparisons across traits, with positive coefficients indicating a positive contribution to heritability conditional on the other annotations included in the model (Methods). Triangles denote significant enrichment (one-sided test, Benjamini-Hochberg FDR *p* < 0.05, corrected jointly across both atlases); circles, not significant. Dot size is proportional to −log10(*p*) for the S-LDSC regression coefficient. Only the most strongly enriched of the 132 body-atlas annotations are shown (Supplementary Table 14). **(C)** ALSI enrichment (S-LDSC regression coefficient, *x* axis) versus ALSI’s cross-trait rank (*y* axis) at each brain and body cell type; for instance, the rank 1 denotes that ALSI is the most enriched of the 75 GWAS traits tested at that cell type. Point color denotes brain neuronal class (excitatory/EN, inhibitory/IN, non-neuronal) or body organ system, point shape marks panel-A test-wide significance (triangles, FDR *p* < 0.05), and point size denotes the *p* value of the ALSI LD score regression; the line is a linear fit. Labelled points are the three FDR-significant body cell types (fetal adrenal-cortical, cholangiocyte and hepatoblast).

Only the most strongly enriched of the 132 body-atlas annotations are shown (Supplementary Table 14). **(C)** ALSI enrichment (S-LDSC regression coefficient, *x* axis) versus ALSI’s cross-trait rank (*y* axis) at each brain and body cell type; for instance, the rank 1 denotes that ALSI is the most enriched of the 75 GWAS traits tested at that cell type. Point color denotes brain neuronal class (excitatory/EN, inhibitory/IN, non-neuronal) or body organ system, point shape marks panel-A test-wide significance (triangles, FDR *p* < 0.05), and point size denotes the *p* value of the ALSI LD score regression; the line is a linear fit. Labelled points are the three FDR-significant body cell types (fetal adrenal-cortical, cholangiocyte and hepatoblast).

To determine whether these signals reflected relative prioritization of ALSI rather than broad enrichment of these annotations across complex traits, we compared ALSI with 74 additional GWAS within each cell type. ALSI ranked among the top five of 75 traits in all three significant peripheral annotations (rank 1 for fetal adrenal-cortical cells, 2 for cholangiocytes and 5 for hepatoblasts; **Fig. 3C**). This relative prioritization was markedly stronger than for the cortical annotations, where ALSI ranked thirteenth through twenty-fifth, and was outranked mainly by cognitive, educational and psychiatric traits (e.g., educational attainment, intelligence, schizophrenia, depression). Thus, the hepatobiliary and adrenal annotations showed greater relative specificity for ALSI compared to other complex traits.

### ALSI shares genetic architecture with neuropsychiatric, inflammatory and aging-related traits

We next sought to evaluate overlapping genetic architecture between ALSI and other disease phenotypes relevant to AL by estimating genetic correlations between our latent construct and 41 cardiometabolic, neuropsychiatric, inflammatory, and aging-related traits. The largest magnitude genetic correlations were observed for traits related to latent factor components, including type 2 diabetes (*r_g_* = 0.74; *p* < 2×10^−12^), BMI (*r_g_* = 0.73; *p* < 2×10^−12^), triglycerides (*r_g_* = 0.52; *p* < 2×10^−12^), and high blood pressure (*r_g_* = 0.45; p < 2×10^−12^; Supplementary Table 15). Beyond these expected associations, significant positive correlations extended to several stress-related and neuropsychiatric phenotypes, including PTSD (*r_g_* = 0.24; *p* = 1.92×10^−7^), insomnia (*r_g_* = 0.16; *p* = 4.69×10^−13^), and major depressive disorder (*r_g_* = 0.11; *p* = 1.70×10^−9^; **Fig. 4A**). Genetic overlap extended to cerebrovascular and inflammatory diseases, including stroke (*r_g_* = 0.25; *p* = 4.45×10^−15^), rheumatoid arthritis (*r_g_* = 0.16; *p* = 2.17×10^−10^), and multiple sclerosis (*r_g_* = 0.11; *p* = 1.54×10^−6^). Inverse correlations were observed for longevity (*r_g_* = -0.29; *p* = 2.26×10^−10^), anorexia nervosa (*r_g_* = -0.26; *p* = 5.63×10^−26^), Alzheimer’s disease (AD; *r_g_* = -0.14; *p* = 2.91×10^−7^), and schizophrenia (*r_g_* = -0.12; *p* = 8.07×10^−12^).

**Figure 4.**
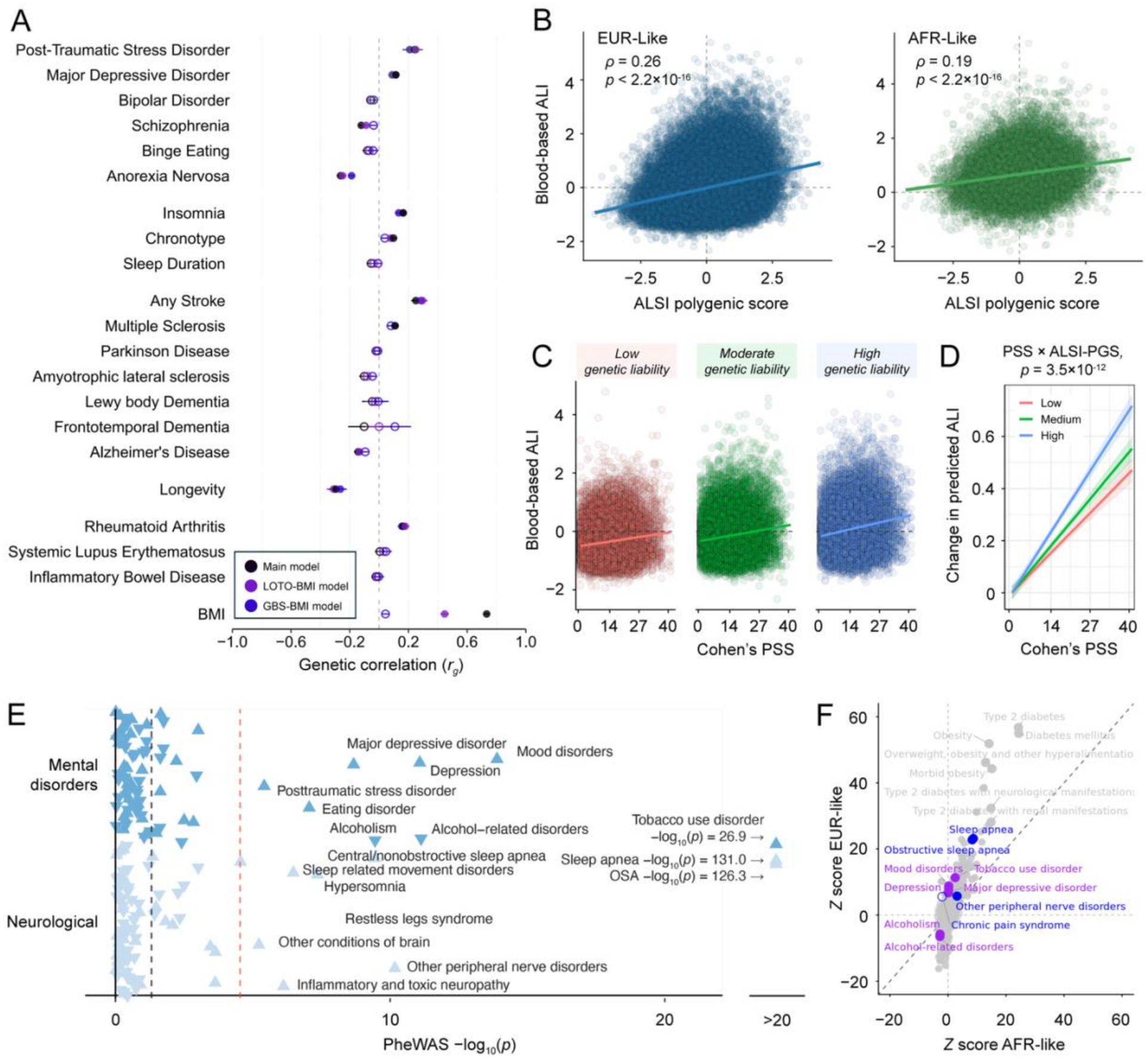
Phenotypic associations of allostatic load susceptibility index (ALSI) liability. **(A)** Genetic correlations of ALSI with selected psychiatric, neurological, inflammatory, and aging-related traits (Supplementary Table 15). Genetic correlations were estimated with the primary EUR-like ALSI model, a leave-one-trait-out model excluding BMI (LOTO-BMI), and a GWAS-by-subtraction model which removed BMI-associated genetic variation from correlated component traits (GBS-BMI). Point fill denotes significance (filled) or non-significance (open); error bars denote standard error (s.e.). **(B)** Associations between ALSI polygenic scores (PGS) and a blood-based allostatic load index (ALI) in All of Us were assessed for EUR-like (left) and AFR-like (right) participants. Inset values report Spearman correlations between ALSI-PGS and ALI. **(C)** Association between Cohen’s Perceived Stress Scale (PSS) score and blood-based ALI across low, moderate, and high ALSI polygenic-liability groups in EUR-like participants. **(D)** Change in model-predicted ALI across PSS scores for low, moderate, and high ALSI-PGS groups. Predicted values were expressed such that each trajectory represents the change in predicted ALI from baseline perceived stress (PSS = 0). Shaded regions indicate 95% confidence intervals, and the reported *p* value corresponds to the continuous PSS × ALSI-PGS interaction term including EUR-like participants. The corresponding AFR-like analysis is shown in Supplementary Fig. 9. **(E)** Phenome-wide association study (PheWAS) results from the cross-ancestry meta-analysis, displaying the neurological and mental-disorder categories (all associations reported in Supplementary Table 16). Direction of effect is denoted by triangle orientation, and the red dashed line indicates the Bonferroni-corrected significance threshold (p < 0.05/1,686). **(F)** Concordance of PheWAS effect estimates between EUR-like and AFR-like participants, expressed as Z scores. Individual phenotypes are shown in grey, while selected neurological and mental-disorder phenotypes are highlighted in blue and purple, respectively, with filled points denoting phenotypes significant in the cross-ancestry meta-analysis.

Given the considerable contribution of BMI to ALSI (factor loading *β* = 0.60; SE = 0.03), as well as its established genetic relationship with neuropsychiatric traits, we next examined these relationships after excluding genetic variation attributable to BMI. Genetic correlations were re-estimated under two models, the LOTO-BMI model (which omits BMI from ALSI estimation) and a GWAS-by-subtraction (GBS) model to remove all BMI-associated genetic variation from correlated component traits (**Supplementary Note B**). Genetic correlations were preserved for the majority of traits after GBS (**Fig. 4A**). Interestingly, the somewhat unexpected inverse correlations with schizophrenia (GBS *r_g_* = -0.04; *p* = 0.084) and AD (*r_g_* = -0.09; *p* = 0.002) were attenuated and no longer significant following GBS (*p* < 0.05/41), suggesting a greater contribution of BMI-associated variation to these relationships.

### Polygenic liability of ALSI is associated with measured allostatic load, perceived stress, and clinical diagnoses

Finally, in order to test the individual-level phenotypic expression of ALSI liability, we generated ALSI polygenic scores (PGS) and compared them with an independently derived blood-based ALI measure (**Supplementary Note C**) in the All of Us (AoU) Research Program ^39^. ALSI-PGS were positively correlated with measured ALI in both EUR-like (Spearman’s *ρ* = 0.26, *p* < 2.2×10^−16^) and AFR-like (Spearman’s *ρ* = 0.19, *p* < 2.2×10^−16^) participants (**Fig. 4B**). In covariate-adjusted models, higher ALSI-PGS was associated with greater ALI in both EUR-like (*β* = 0.21, 95% CI 0.208-0.218, *p* < 2.2×10^−16^) and AFR-like (*β* = 0.128, 95% CI 0.120-0.136, *p* < 2.2×10^−16^) participants, explaining an additional 6.9% and 3.3% of ALI variance, respectively.

Self-reported stress — evaluated using Cohen’s Perceived Stress Scale ^40^ (PSS) — has previously been associated with measured ALI ^41^, prompting us to next test the additive and interactive associations of PSS and ALSI-PGS with measured ALI. PSS was positively associated with ALI in both EUR-like and AFR-like participants (**Supplementary Fig. 8**). Incorporation of ALSI-PGS explained an additional 6.46% of variance in ALI among EUR-like participants (total *R*^2^ = 0.104; F[1, 45031] = 3246.96, *p* < 2.2×10^−16^) and 3.01% among AFR-like participants (total *R*^2^ = 0.066; F[1, 5392] = 173.60, *p* < 2.2×10^−16^). In EUR-like participants, a significant interaction between perceived stress and ALSI-PGS was also observed (**Fig. 4C**), such that the positive association between PSS and measured ALI was stronger at higher ALSI-PGS (interaction *β* = 0.003, 95% CI 0.002-0.004, *p* = 3.5×10^−12^; **Fig. 4D**). No significant interaction was observed in AFR-like participants (*p* = 0.23; **Supplementary Fig. 9**); however, meta-analysis of ancestry-specific interaction estimates supported a significant overall PSS × ALSI-PGS interaction (*β* = 0.003, 95% CI 0.002-0.004, *p* < 0.0001), with no evidence of between-ancestry heterogeneity (*Q*(1) = 2.13; *p* = 0.14).

We next examined the clinical phenotypic spectrum associated with ALSI-PGS using phenome-wide association analyses (PheWAS), which identified 302 associated traits in cross-ancestry meta-analysis (**Supplementary Fig. 10** and Supplementary Table 16). Consistent with genetic correlations, the strongest associations were observed for endocrine/metabolic (*e.g.*, type 2 diabetes and obesity, *p* < 2×10^−16^) and circulatory system (*e.g.* hypertension, *p* < 2×10^−16^) domains. Complementing this anticipated cardiometabolic profile, significant positive associations (Bonferroni *p* < 0.05/1686) were observed within neurological and mental disorder domains (**Fig. 4E**) for phenotypes including sleep apnea (*p* < 2×10^−16^), tobacco-use disorder (*p* < 2×10^−16^), mood disorders (*p* = 1.3×10^−14^), and PTSD (*p* = 3.9×10^−6^). Effect estimates were directionally concordant across ancestry-stratified analyses (Spearman’s *ρ* = 0.51; *p* < 2.2×10^−16^; **Fig. 4F**), with 65 associations shared between the 287 significant phenotypes in EUR-like and 67 in AFR-like participants. Notably, within neurological and mental-disorder domains, only sleep apnea and obstructive sleep apnea reached significance in AFR-like participants, while other neuropsychiatric phenotypes identified in the meta-analysis were predominantly supported by the EUR-like analysis.

## Discussion

We investigated a shared genetic dimension underlying conventional blood-based AL measures. AL is thought to reflect the cumulative physiological burden imposed by repeated stress exposure, with the magnitude of that burden shaped by individual differences in environmental exposure, behavioral response, and genetic and developmental background ^8^. More recent work has identified epigenetic ^42^ and proteomic ^43^ correlates of AL, highlighting how this accumulated physiological state is represented across multiple levels of biological organization ^44^. Yet, because this process depends not only on exposure but also on intrinsic differences in physiological response, measured ALI likely reflects both *acquired* burden and individual differences in *susceptibility* to that burden. Therefore, AL theory suggests a coherent inherited component, with recent multivariate genomic work providing initial evidence for shared genetic architecture across traits commonly included in ALIs ^45^.

By modeling the shared genetic liability across component traits, our genetically derived AL latent factor captures overlapping genetic substrates relevant to measured AL. This approach is distinct from a hypothetical GWAS of measured ALI, which we expect would be confounded by consequences of lived stress exposure and less informative for identifying genetic instruments contributing to AL. That our construct derived from cardiovascular, metabolic, and inflammatory traits recapitulates aspects of cardiometabolic biology and shares genetic architecture with brain-related phenotypes is not unexpected *per se*, given the established pleiotropy and polygenicity of the constituent traits included in ALSI. BMI, for instance, has established brain-enriched genetic architecture ^46^ (including loci involved in behavior and energy balance) and shares genetic liability with neuropsychiatric traits (including depression ^47^ and PTSD ^48^). The objective of ALSI is therefore not to argue that the identified signals are unique to AL physiology, but to determine whether this shared genetic covariance across component traits forms a coherent biological construct that is informative within the AL framework and relevant to stress biology and human disease. In this context, the high genetic concordance of ALSI after exclusion of individual components, together with the persistence of key neuropsychiatric and longevity correlations following removal of BMI-associated variation, argues against a signal disproportionately influenced by a single pleiotropic component trait. Consistent with this interpretation, ALSI polygenic scores demonstrated expected associations with phenotypic representations of component traits (*e.g.*, hypertension and type 2 diabetes), while also associating with neuropsychiatric traits. Together, these observations provide a basis for interrogating the biological organization of ALSI liability, rather than treating the construct as a surrogate for a single constituent trait.

ALSI was enriched in tissues positioned to coordinate and execute stress adaptation, with brain enrichment localized to neuronal and astrocytic regulatory elements complemented by peripheral signals selective to adrenal and hepatobiliary cells. This is consistent with the established role of cortical and limbic circuits in behavioral, autonomic, and hypothalamic regulation of stress responses, which the hypothalamic-pituitary-adrenal (HPA) axis translates into adrenal glucocorticoid secretion ^2^. Persistent disruption of glucocorticoid dynamics can influence adiposity, glucose regulation, cardiovascular function, and immunity — the same physiological domains represented among the ALSI components ^49^. Neural regulation of peripheral metabolism extends beyond the classical HPA pathway to central circuits that regulate hepatic glucose production and insulin sensitivity ^50^ as well as the amygdala-hypothalamus-liver pathway through which recurrent stress alters glycemic regulation independently of adrenal or pancreatic glucoregulatory hormones ^51^. Notably, the selective adrenal and hepatobiliary enrichments ranked ALSI amongst the strongest relative signals, suggesting that these peripheral signatures were comparatively specific. Hepatoblast and cholangiocyte enrichments are consistent with the liver’s broader role in integrating endocrine, metabolic, and inflammatory physiology, including regulation of systemic glucocorticoid homeostasis ^52^. The fetal identity of the adrenal and hepatobiliary annotations raises the possibility that some regulatory architecture is established during development ^53^; although fetal annotations do not establish prenatal variant action. Together, the central neural and peripheral adrenal-hepatobiliary signals suggest that ALSI is distributed across regulatory programs linking central integration of physiological challenge with endocrine and metabolic physiology.

Mechanistically, ALSI signals converge on pathways involved in redox and energetic homeostasis, inflammatory regulation, and lipid metabolism, all of which contribute to maintaining physiological stability under changing demands ^7^. Enrichment for oxidation-reduction pathways together with prioritized mitochondrial genes highlights mitochondrial energetics as a key component of the ALSI signal. For example, *NDUFS3* encodes a core component of mitochondrial complex I required for mitochondrial oxidative phosphorylation ^54^ and *MTCH2* encodes a mitochondrial membrane protein involved in cellular metabolism ^55^, which has been implicated in neuronal mitochondrial function and hippocampal-dependent cognitive function ^56^. These findings can be contextualized within the theory of mitochondrial AL, in which repeated exposure to stress mediators places sustained energetic demands on mitochondria and challenges redox and metabolic homeostasis ^28^. Experimental models further suggest that prolonged glucocorticoid exposure increases energy expenditure and alters the balance between glycolytic and mitochondrial energy production ^57^, providing one possible link between systemic stress signaling and the energetic processes implicated by ALSI.

A second prominent feature of ALSI involved inflammatory and proteostatic regulation, with the direction of pathway enrichment suggestive of diminished regulatory restraint over inflammatory cytokine signaling rather than nonspecific immune activation. We observed reduced activity of gene sets involved in suppression of type I interferons and IL-6, together with reduced activity of pathways involved in NF-κB regulation. The ALSI inflammatory regulation signal was further supported by individual gene prioritization which identified *MADD* — a TNF-ɑ-associated signaling protein ^58^ implicated in neuronal survival under oxidative and cytokine stress ^59^, *PSMC3* — which is linked to dysregulated type I interferon signaling and proteasome dysfunction ^60^, and *C1QTNF4* — which is implicated in metabolic regulation^61^ and IL-6-associated anti-inflammatory signaling related to AD ^62^. The observed localization of ALSI heritability to astrocytic regulatory elements further contextualizes these findings on a cellular scale, with human astrocyte-model studies implicating IL-6 and type I interferon signaling, specifically, in inflammatory state transitions ^63^. Together, these findings place astrocyte inflammatory regulation within the broader cellular context of ALSI-associated variation and biology of stress adaptation.

Phenotypically, associations with neuropsychiatric conditions localized to stress, mood, and sleep disorders across both summary-level genetic correlations and individual-level polygenic score analyses. PTSD, depression, insomnia, and sleep apnea repeatedly emerged across complementary approaches, with key genetic correlations persisting after removal of BMI-associated variation; such combinations of symptoms have been observed among highly stress-exposed military populations with operator syndrome ^64^. This pattern is also consistent with broader evidence implicating inflammatory and metabolic dysregulation across neuropsychiatric ^65^ and sleep disorders ^66^. The negative genetic correlation between ALSI and longevity also substantiates contemporary geroscience models in which mitochondrial function, proteostasis, inflammatory regulation, and metabolic resilience (all signals which we observed in ALSI) contribute to shaping vulnerability to multimorbidity and mortality among aging individuals ^67^. That said, we did observe a somewhat unexpected inverse genetic correlation between ALSI and AD; however, this association was weak and attenuated in the BMI GWAS-by-subtraction model, suggesting an underlying sensitivity to BMI-related architecture which is corroborated by the complex and non-linear relationship between BMI and AD across the life course ^68,69^. Furthermore, a subset of prioritized genes have been previously implicated in neurodegenerative biology ^62,70,71^, highlighting how more localized signals within ALSI may more accurately capture its association with neurodegeneration traits.

Finally, we observed a positive relationship between ALSI polygenic liability and a blood-based ALI from participants in AoU, with ALSI-PGS strengthening the association between participant-reported perceived stress and measured ALI. This interaction maps onto McEwen’s original conceptualization of AL ^8^ (*i.e.*, McEwen 1998, Figure 1), in which the physiological consequences of stress exposure are influenced both by how a challenge is perceived ^72^ and by the physiological state of the individual shaped by genetic factors, behavior, and lifestyle. Factors contributing to allostatic burden emerge across nested macro-, exo-, micro-, and individual-level determinants ^24^, highlighting multiple potentially modifiable levels for intervention ^22^. At the individual level, behavioral and perceptual processes represent one plausible target; for example, Transcendental Meditation has been shown in randomized trials to reduce perceived stress and improve selected cardiometabolic risk markers that overlap with physiological domains captured by ALIs ^73,74^. In this context, our findings suggest that inherited variation may influence not only baseline allostatic physiology, but also the extent to which perceived stress is expressed as multisystem physiological burden.

There are several important limitations of our derivation of a genetic construct for inherited AL susceptibility. The purpose of this study was to recapitulate conventional blood-based ALIs through a genetic lens, and therefore our ALSI construct is limited to similar constraints related to available and feasible biomarkers. That is, ALSI does not encompass all physiological domains implicated in AL. In particular, primary neuroendocrine and autonomic mediators were not included due to their substantial circadian and context-dependent variability which is inadequately captured by opportunistic clinical measurements in the absence of a specific and standardized research protocol ^75^. Moreover, measures such as cortisol and DHEA-S (dehydroepiandrosterone sulfate) are often sparsely ascertained in large-scale EHR-based cohorts and are therefore often excluded from contemporary ALI constructs ^20^. Second, downstream post-GWAS systems biology analyses were restricted to the EUR-like model because available transcriptomic and cell-type regulatory resources remain predominantly derived from EUR-like populations and current best practices favor ancestry-matched models ^76^.

Overall, our findings establish a genetic framework for investigating individual differences in allostatic physiology, linking shared inherited variation across cardiovascular, metabolic, and inflammatory traits to central and peripheral regulatory biology, perceived stress, and brain-related disease. Crucially, this framework builds upon the traditional conceptualization of AL by situating physiological dysregulation captured by conventional blood-based ALIs within the broader biological substrates of stress-responsive neural and peripheral systems. In doing so, ALSI extends McEwen’s original framework – which posits that AL accumulation reflects the interplay of genetic factors, behavior, and experience – by underscoring inherited susceptibility as a potential moderator of the relationship between perceived stress and physiological burden. Such differences may help explain why individuals exposed to similar stressors experience divergent trajectories of physiological dysfunction and disease. Future studies integrating longitudinal stress exposures with repeated ALI measurements will be important for determining how inherited liability shapes the accumulation of AL over the life course and identifying potentially modifiable pathways for intervention.

## Methods

### Genomic structural equation modeling

Biomarker traits were selected based on our previously constructed blood-based ALI ^77^. GWAS summary statistics for systolic blood pressure (SBP), diastolic blood pressure (DBP), high-density lipoprotein cholesterol (HDL), triglycerides (TRG), body mass index (BMI), hemoglobin A1c (A1C), and C-reactive protein (CRP) were obtained from publicly available Veterans Affairs Million Veteran Program (MVP) data (dbGaP Study Accession: phs002453.v1.p1) ^78^. Analyses were performed separately using summary statistics from participants with genetic ancestry most similar to European (EUR-like) and African (AFR-like) reference populations, with trait-specific EUR-like sample sizes ranging from *N* = 20,588 to 425,743 (Supplementary Table 1).

Genomic structural equation modeling (gSEM) was performed using GenomicSEM (version 0.0.5), as previously described ^25^. Briefly, summary statistics were first restricted to HapMap3 variants and multivariable LD score regression (LDSC) was run to obtain the genetic covariance matrix and corresponding sampling covariance matrix, along with SNP-based heritabilities (SNP-*h*^2^) and pairwise genetic correlations (*r_g_*). Next, confirmatory factor models were specified and estimated using Diagonally Weighted Least Squares (DWLS), with model fit assessed using *a priori* criteria defined by a Comparative Fit Index (CFI) > 0.90 and Standardized Root Mean Square Residual (SRMR) < 0.08 ^79^. The ALSI factor was initially specified in the EUR-like group using all seven biomarker indicators; however, this model did not meet prespecified fit criteria, and DBP, which had a non-significant factor loading, was excluded from the final model (**Supplementary Note A**). The final EUR-like ALSI model included SBP, HDL, TRG, BMI, A1C, and CRP while the final AFR-like ALSI model omitted CRP due to non-significant SNP-*h*^2^ leading to estimation instability; both models included residual genetic covariance constraints specified between HDL-TRG and TRG-BMI.

### Multivariate GWAS

SNP effects on the latent ALSI factor were estimated in a multivariate GWAS using the *userGWAS* function in GenomicSEM. Genomic loci of interest were identified and annotated using Functional Mapping and Annotation of Genome-Wide Association Studies (FUMA; version 1.8.3) ^26^. Genome-wide significance was established as *p* < 5 × 10^−8^, with independently significant SNPs identified at an LD threshold *r*^2^ < 0.6 and lead SNPs further defined at *r*^2^ < 0.1. Genomic risk loci were constructed by merging LD blocks of the lead SNPs located within 250 kb of one another. Two complementary approaches were used to evaluate whether the identified genetic signal reflected the common ALSI factor as opposed to disproportionate effects from an individual indicator trait. SNP-specific heterogeneity was quantified using the *Q_SNP_* statistic, a *χ*^2^ -distributed heterogeneity index testing whether the pattern of SNP effects across indicator traits deviates from that expected under the common factor. Additionally, leave-one-trait-out (LOTO) analyses were performed in the EUR-like group by iteratively re-estimating the ALSI common factor after the omission of each indicator trait; genetic correlation between each LOTO model and the primary six-indicator model were then estimated to assess the robustness of the latent genetic construct to exclusion of individual traits. We additionally performed a GWAS-by-subtraction analysis ^80^ of the ALSI construct, conditioning on the genetic architecture of BMI, to reassess genetic correlations with external phenotypes after accounting for genetic variation in the ALSI factor that substantially overlapped with BMI (**Supplementary Note B** and **Supplementary Fig. 11**).

### Gene- and tissue-based annotation

Biological annotation was performed for the primary EUR-like ALSI multivariate GWAS using two complementary approaches: Multi-marker Analysis of GenoMic Annotation (MAGMA; version 1.10) ^81^ and Gene-level Joint Analysis of functional SNPs in Cosmopolitan Cohorts (JEPEGMIX3-P) ^29,30^.

Tissue- and gene-based analyses using MAGMA were implemented using FUMA (version 1.8.3) ^26^. For gene-based association testing with MAGMA, SNPs were mapped to 18,946 protein-coding genes based on Ensembl annotations (v102), with gene-level associations estimated using the SNP-wise mean model. Significant genes were identified after Bonferroni correction for multiple comparisons (*p* < 0.05/18,946). Tissue-specific enrichment was evaluated using the MAGMA gene-property test to assess the average gene-expression per tissue conditioning on average expression across the 54 Genotype-Tissue Expression (GTEx, version 8) ^82^ tissues.

We next performed transcriptome-wide association analysis (TWAS) using JEPEGMIX3-P, an LD-aware approach that supports both gene- and pathway-level analyses. Analyses were performed across the 13 available central nervous system (CNS) GTEx tissues (version 8), and significant genes were identified using FDR correction separately within each tissue (FDR *p* < 0.05). Tissue-level enrichment of TWAS associations was assessed by comparing the proportion of significant gene-tissue associations within each tissue with the proportion across all remaining CNS tissues using one-sided Fisher’s exact tests, with Bonferroni-corrected significance defined as *p* < 0.05/13. Pathway enrichment analysis was performed across 35,134 gene sets from the Molecular Signatures Database (MSigDB; version v2025.1.Hs) ^83^. Pathway associations were evaluated separately within each of the 13 CNS tissues, with significance defined using within-tissue correction for multiple comparisons (FDR *p* < 0.05). Enrichment of MSigDB collections and subcollections among significant pathways was subsequently assessed using one-sided Fisher’s exact tests with FDR correction for multiple comparisons.

### Partitioned heritability of cell-type-resolved open chromatin

We used stratified LD score regression (S-LDSC) ^84^ to test whether ALSI SNP-*h*^2^ was enriched in cell-type-specific open-chromatin regions (OCRs). We drew OCRs from two atlases: 24 cortical cell types from the PsychAD single-nucleus ATAC-seq atlas. ^37^, and 132 adult and fetal cell types from the human whole-body chromatin accessibility atlas of Zhang *et al.* ^38^. From the whole-body atlas, we first excluded neuronal and glial cell types, because neural cells are covered at higher resolution by the cortical atlas, which keeps this analysis focused on peripheral cell types; and second replaced numbered sub-clusters with their merged parent annotation, because sub-clusters of the same cell type share most of their peaks. Using the parent annotation avoids near-redundant tests, lowers the multiple-testing burden, and gives larger annotations that S-LDSC estimates more reliably. Peaks were extended by 500 base-pairs (bp) on both sides to cover nearby regulatory variants. LD scores were computed from the 1000 Genomes Phase 1 European reference panel, restricted to HapMap3 SNPs, and the MHC region was excluded. Enrichment was measured by the annotation’s regression coefficient, tested with a one-sided test (coefficient > 0). *P*-values were corrected with the Benjamini–Hochberg procedure jointly across all 156 annotations (24 from brain and 132 from whole-body), and FDR *p* < 0.05 was considered significant.

### Genetic correlation estimates

Genetic correlations between ALSI and external traits were estimated using cross-trait LDSC ^84^. GWAS summary statistics were filtered to HapMap3 variants, excluding the major histocompatibility complex (MHC) region, and genetic correlations were estimated using European-ancestry LD scores and regression weights from the 1000 Genomes Project. Both SNP-heritability and cross-trait genetic covariance intercepts were estimated without constraints, allowing LDSC to account for potential sample overlap and correlated confounding. We evaluated 41 external phenotypes spanning cardiometabolic, inflammatory, neurological, psychiatric, sleep, and aging-related domains; correlations with individual biomarker traits used to construct ALSI were additionally reported (Supplementary Table 15). Phenotypes represented by multiple GWAS sources were included as sensitivity analyses, with primary reported correlations selected *a priori* based on (1) studies that did not include MVP participants, where available, to minimize potential sample overlap with the ALSI discovery cohort and (2) the most recent large-scale GWAS. Statistical significance was defined using Bonferroni correction across the 41 phenotypes (*p* < 0.05/41). To evaluate the extent to which genetic correlations were attributable to BMI-specific genetic variation, additional correlations with external traits were estimated using two BMI-adjusted ALSI constructs: the LOTO model excluding BMI (ALSI LOTO-BMI) and the BMI-subtracted ALSI construct derived using GWAS-by-subtraction (ALSI-GBS; **Supplementary Note B**).

### Polygenic scores

Cross-population polygenic score (PGS) weights were generated from EUR-like and AFR-like ALSI summary statistics using PRS-CSx ^85^ (version 1.1.0). PRS-CSx jointly models ancestry-specific summary statistics and LD reference panels under shared continuous shrinkage priors to estimate population-specific SNP effects; these estimates were also combined using inverse-variance-weighted meta-analysis (--meta=True) to generate cross-population PGS weights ^86^.

PGS were calculated in the All of Us (AoU) Research Program ^39^ using cross-population weights and genotype data from the Controlled Tier (version 8; *N* = 393,601) short-read whole-genome sequencing allele count/allele frequency (ACAF) threshold call set. Scores were constructed separately in EUR-like and AFR-like participants using Plink2 ^87^ (version 2.0.0-a.6.9LM 64-bit; 29 Jan 2025) and normalized within ancestry groups. Our analyses included EUR-like (*N =* 91,271) and AFR-like (*N =* 28,050) participants with available electronic health record data and sufficient biomarker data to construct the blood-based ALI (described below). To reduce potential participant overlap between the MVP discovery cohort and the All of Us target cohort, participants reporting a history of military service on the All of Us “The Basics” survey ^88^ were excluded.

Relationships between the ALSI PGS, blood-based ALI, and perceived stress were evaluated using ordinary least-squares linear regression adjusting for baseline covariates including sex, age at the most recent EHR event, and the first ten genetic principal components (PCs). Incremental variance explained was quantified as the change in model *R*^2^ following the addition of a predictor.

### Blood-based allostatic load index

Blood-based ALI was estimated in AoU using Controlled Tier data (version 8) based on established AL frameworks ^20,24^ and our prior work ^77^. Selected anthropometric and blood-based biomarkers corresponded to the same physiological domains represented in ALSI including systolic and diastolic blood pressure (BP), high-density lipoprotein (HDL) cholesterol, triglycerides, BMI, hemoglobin A1c, and C-reactive protein. Biomarker values were first filtered to remove non-interpretable or physiologically implausible values, and distributions were winsorized at 1% and normalized to a 0-1 scale. Participant-level mean values were calculated for each biomarker. To obtain an overall estimate of allostatic load, a single latent ALI factor was estimated using confirmatory factor analysis (CFA) with a maximum likelihood estimator and robust standard errors in *lavaan* ^89^ (version 0.6.21) with missing data handled using full information maximum likelihood (FIML). Analyses were restricted to participants with available data for the three physical measurements (*i.e.,* BMI, systolic BP, and diastolic BP) and at least one additional blood-based biomarker (*N =* 226,894) to reduce estimation errors due to missingness (**Supplementary Fig. 12**). Because variation in AL has been previously observed across racial and ethnic groups ^90^, we evaluated whether the latent ALI construct demonstrated comparable measurement properties across race-ethnicity groups with measurement-invariance assessment using multi-group CFA ^91^. Latent factor scores derived from the race-ethnicity model were used as the primary ALI measure. Additional details on model specification, fit, factor loadings, and measurement invariance testing are provided in **Supplementary Note C**.

### Perceived stress

Perceived psychological stress was estimated using the 10-item Cohen’s Perceived Stress Scale (PSS) ^40^, which was included as part of the AoU Social Determinants of Health Survey ^92^. Cohen’s PSS is an instrument designed to assess perceived psychological stress over the preceding month, adding an additional dimension of stress vulnerability and resilience in AoU ^93^. The score is calculated on a Likert scale with 0 to 4 points assigned per item and summed across all items to generate a total score ranging from 0 to 40. PSS was analyzed as a continuous measure in primary analyses and additionally grouped into established stress strata as low (0-13), moderate (14-26), or high (27-40) for visualization. Association testing including PSS was limited to participants who responded to all ten items of the instrument (*n =* 50,453). To test whether ALI genetic liability modified the relationship between perceived stress and blood-based ALI, an interaction term between PSS and ALSI-PGS was included in the regression model. For visualization of the interaction, ALSI-PGS were categorized into low, moderate, and high polygenic-liability categories and predicted ALI trajectories were plotted across the observed PSS range expressed as relative change compared to a PSS score of 0.

### Phenome-wide association study

Phenome-wide association studies (PheWAS) were performed to identify phenotypic associations with ALSI-PGS using AoU Controlled Tier (version 8) data. Analyses were conducted using PheTK ^94^ (version 0.2.5), which is a Python module for large-scale PheWAS in EHR-linked biobanks. Binary phenotypes were mapped to phecodes (version 1.2) ^95,96^ from available *International Classification of Diseases*, Ninth Revision (ICD-9) and Tenth Revision (ICD-10) diagnosis codes in the EHR.

Participants were identified as cases for a given phecode when at least two qualifying diagnosis codes were present in the EHR, and analyses were restricted to phenotypes with at least 50 cases within each ancestry group. Associations between each phecode and ALSI-PGS were estimated separately in EUR-like and AFR-like participants using logistic regression, adjusting for age, sex, EHR observation length, total number of unique diagnosed conditions, and the first ten PCs. Ancestry-specific estimates were then meta-analyzed using a fixed-effect inverse-variance-weighted meta-analysis in METAL ^97^ (version release 2011-03-25). Statistical significance was defined using a Bonferroni-corrected threshold of *p* < 0.05/1,686.

## Acknowledgments

We thank the participants of the Million Veteran Program and the All of Us Research Program for their contributions to this research. We also acknowledge the U.S. Department of Veterans Affairs and the National Institutes of Health for making these data available.

## Author contributions

T.H.W.: Conceptualization, methodology, formal analysis, data curation, software, investigation, validation, visualization, writing – original draft, and writing – review & editing. J.B.: Methodology, formal analysis, data curation, software, investigation, visualization, writing – original draft, and writing – review & editing. C.C. and P.B.B.: Methodology, software, resources, supervision, and writing – review & editing. P.D., L.S. and J.F.F.: Methodology, software, resources, and writing – review & editing. E.J.B.: Conceptualization, supervision, project administration, and writing – review & editing. P.R.: Conceptualization, methodology, resources, supervision, project administration, and writing – review & editing. T.B.B.: Conceptualization, methodology, investigation, resources, supervision, project administration, and writing – review & editing.

## Ethics declaration

This study involved analyses of publicly available GWAS summary statistics from the Million Veteran Program and de-identified participant-level data from the All of Us Research Program. For each research program, participants provided informed consent under their respective protocols. All analyses involving All of Us data were conducted in accordance with the program’s Responsible Conduct of Research and Data Use policies.

## Data availability

GWAS summary statistics from the Veterans Affairs MVP are publicly available through dbGaP (Study Accession: phs002453.v1.p1) ^78^. Individual-level survey, genetic, and linked electronic health record (EHR) data from the AoU Research Program ^39^ (Controlled Tier, version 8) are available to approved researchers through the All of Us Researcher Workbench.

## References

1. Galluzzi, L., Yamazaki, T. & Kroemer, G. Linking cellular stress responses to systemic homeostasis. Nat Rev Mol Cell Biol 19, 731–745 (2018).

2. Russell, G. & Lightman, S. The human stress response. Nat Rev Endocrinol 15, 525–534 (2019).

3. Lupien, S. J., McEwen, B. S., Gunnar, M. R. & Heim, C. Effects of stress throughout the lifespan on the brain, behaviour and cognition. Nat Rev Neurosci 10, 434–445 (2009).

4. Guidi, J., Lucente, M., Sonino, N. & Fava, G. A. Allostatic Load and Its Impact on Health: A Systematic Review. Psychother Psychosom 90, 11–27 (2020).

5. Musazzi, L. & Marrocco, J. The Many Faces of Stress: Implications for Neuropsychiatric Disorders. Neural Plasticity 2016, 8389737 (2016).

6. Beatty, Z. G., Kearney, M. G., Ponomareva, O. & Ressler, K. J. Neurobiology of Posttraumatic Stress Disorder: Circuits, Genomics, and Treatment. Annual Review of Neuroscience 49, 309–329 (2026).

7. Sterling, P. & Eyer, J. Allostasis: A New Paradigm to Explain Arousal Pathology. Handbook of of Life Stress, Cognition and Health (1988).

8. Mcewen, B. S. Protective and Damaging Effects of Stress Mediators. The New England Journal of Medicine (1998).

9. McEwen, B. S. & Stellar, E. Stress and the Individual: Mechanisms Leading to Disease. Archives of Internal Medicine 153, 2093–2101 (1993).

10. McEwen, B. S., Nasca, C. & Gray, J. D. Stress Effects on Neuronal Structure: Hippocampus, Amygdala, and Prefrontal Cortex. Neuropsychopharmacol 41, 3–23 (2016).

11. Mograbi, K. D. M., Suchecki, D., da Silva, S. G., Covolan, L. & Hamani, C. Chronic unpredictable restraint stress increases hippocampal pro-inflammatory cytokines and decreases motivated behavior in rats. Stress 23, 427–436 (2020).

12. Frank, M. G., Fonken, L. K., Watkins, L. R. & Maier, S. F. Acute stress induces chronic neuroinflammatory, microglial and behavioral priming: A role for potentiated NLRP3 inflammasome activation. *Brain*, Behavior, and Immunity 89, 32–42 (2020).

13. de Oliveira, C., Sabbah, W. & Bernabé, E. Allostatic load and depressive symptoms in older adults: An analysis of 12-year panel data. Psychoneuroendocrinology 152, 106100 (2023).

14. Carbone, J. T., Dell, N. A., Issa, M. & Watkins, M. A. Associations between Allostatic Load and Posttraumatic Stress Disorder: A Scoping Review. Health Soc Work 47, 132–142 (2022).

15. Piotrowski, P. et al. Allostatic load index and its clinical correlates at various stages of psychosis. Schizophr Res 210, 73–80 (2019).

16. Johnson, N. B., Jones, E. M., Ovbiagele, B., Markovic, D. & Towfighi, A. Effects of Allostatic Load on Long-Term Survival After Stroke. Stroke 56, 87–94 (2025).

17. Harris, J. et al. Allostatic load predicts racial disparities in intracerebral hemorrhage cognitive outcomes. Sci Rep 12, 16556 (2022).

18. Gou, Y. et al. Association of allostatic load with all-cause and cause-specific dementia: A prospective cohort study. A&D Transl Res & Clin Interv 11, e70108 (2025).

19. D’Amico, D., Amestoy, M. E. & Fiocco, A. J. The association between allostatic load and cognitive function: A systematic and meta-analytic review. Psychoneuroendocrinology 121, 104849 (2020).

20. McCrory, C. et al. Towards a consensus definition of allostatic load: a multi-cohort, multi-system, multi-biomarker individual participant data (IPD) meta-analysis. Psychoneuroendocrinology 153, 106117 (2023).

21. McEwen, B. S. Neurobiological and Systemic Effects of Chronic Stress. Chronic Stress 1, 2470547017692328 (2017).

22. McEwen, B. S. Physiology and Neurobiology of Stress and Adaptation: Central Role of the Brain. Physiological Reviews 87, 873–904 (2007).

23. Seeman, T. E., McEwen, B. S., Singer, B. H., Albert, M. S. & Rowe, J. W. Increase in urinary cortisol excretion and memory declines: MacArthur studies of successful aging. J Clin Endocrinol Metab 82, 2458–2465 (1997).

24. Juster, R.-P., McEwen, B. S. & Lupien, S. J. Allostatic load biomarkers of chronic stress and impact on health and cognition. Neuroscience & Biobehavioral Reviews 35, 2–16 (2010).

25. Grotzinger, A. D. et al. Genomic structural equation modelling provides insights into the multivariate genetic architecture of complex traits. Nat Hum Behav 3, 513–525 (2019).

26. Watanabe, K., Taskesen, E., van Bochoven, A. & Posthuma, D. Functional mapping and annotation of genetic associations with FUMA. Nat Commun 8, 1826 (2017).

27. Sollis, E. et al. The NHGRI-EBI GWAS Catalog: knowledgebase and deposition resource. Nucleic Acids Res 51, D977–D985 (2023).

28. Picard, M., Juster, R.-P. & McEwen, B. S. Mitochondrial allostatic load puts the ‘gluc’ back in glucocorticoids. Nat Rev Endocrinol 10, 303–310 (2014).

29. Chatzinakos, C. et al. JEPEGMIX2: improved gene-level joint analysis of eQTLs in cosmopolitan cohorts. Bioinformatics 34, 286–288 (2018).

30. Chatzinakos, C. et al. TWAS pathway method greatly enhances the number of leads for uncovering the molecular underpinnings of psychiatric disorders. Am J Med Genet B Neuropsychiatr Genet 183, 454–463 (2020).

31. Cornes, B. K. et al. Association of Levels of Fasting Glucose and Insulin With Rare Variants at the Chromosome 11p11.2-MADD Locus. Circulation: Cardiovascular Genetics 7, 374–382 (2014).

32. Shen, P. et al. Investigating the common genetic basis between inflammatory bowel disease and metabolic syndrome through genomic structural equation modeling. PLoS One 20, e0334456 (2025).

33. Maillard, A. M. et al. The 16p11.2 locus modulates brain structures common to autism, schizophrenia and obesity. Mol Psychiatry 20, 140–147 (2015).

34. Godec, J. et al. Compendium of Immune Signatures Identifies Conserved and Species-Specific Biology in Response to Inflammation. Immunity 44, 194–206 (2016).

35. Xie, X. et al. Systematic discovery of regulatory motifs in human promoters and 3′ UTRs by comparison of several mammals. Nature 434, 338–345 (2005).

36. Brentani, H. et al. The generation and utilization of a cancer-oriented representation of the human transcriptome by using expressed sequence tags. Proceedings of the National Academy of Sciences 100, 13418–13423 (2003).

37. Dong, P., et al. Coordinated cellular responses track cognitive outcomes in Alzheimer’s disease. (2026).

38. Zhang, K. et al. A single-cell atlas of chromatin accessibility in the human genome. Cell 184, 5985–6001.e19 (2021).

39. The “All of Us” Research Program. N Engl J Med 381, 668–676 (2019).

40. Cohen, S., Kamarck, T. & Mermelstein, R. A Global Measure of Perceived Stress. Journal of Health and Social Behavior 24, 385 (1983).

41. Morley, F. et al. Perceived stress and allostatic load: Results from the All of Us Research Program. PLoS One 20, e0330106 (2025).

42. Chamberlain, J. D. et al. Development and validation of an epigenetic signature of allostatic load. Biosci Rep 45, 247–262 (2025).

43. Guan, Y., et al. A Circulating Proteomic Signature of Allostatic Load Predicts Multisystem Disease and Mortality. Preprint at 10.21203/rs.3.rs-8881432/v1 (2026).

44. Teferi, H. M. et al. Allostatic load and biological aging among middle aged adults. Psychoneuroendocrinology 183, 107661 (2026).

45. Chai, S., Jin, W., Cui, Z. & Li, B. Genomic structural equation modeling elucidates the genetic mechanisms underlying allostatic load. Compr Psychoneuroendocrinol 27, 100357 (2026).

46. Locke, A. E. et al. Genetic studies of body mass index yield new insights for obesity biology. Nature 518, 197–206 (2015).

47. Sheir, S., Piazza, G. G., Davies, N. M. & Pingault, J.-B. Genetic clusters of BMI reveal symptom-specific causal effects on depression. Mol Psychiatry 10.1038/s41380-026-03830-x (2026) doi:10.1038/s41380-026-03830-x.

48. Sumner, J. A., et al. Letter to the Editor: Posttraumatic stress disorder has genetic overlap with cardiometabolic traits. Psychol Med 47, 2036–2039 (2017).

49. Kivimäki, M., Bartolomucci, A. & Kawachi, I. The multiple roles of life stress in metabolic disorders. Nat Rev Endocrinol 19, 10–27 (2023).

50. Ruud, J., Steculorum, S. M. & Brüning, J. C. Neuronal control of peripheral insulin sensitivity and glucose metabolism. Nat Commun 8, 15259 (2017).

51. Carty, J. R. E. et al. Amygdala-liver signalling orchestrates glycaemic responses to stress. Nature 646, 697–706 (2025).

52. Jenniskens, M. et al. The Hepatic Glucocorticoid Receptor Is Crucial for Cortisol Homeostasis and Sepsis Survival in Humans and Male Mice. Endocrinology 159, 2790–2802 (2018).

53. Fleming, T. P. et al. Origins of lifetime health around the time of conception: causes and consequences. Lancet 391, 1842–1852 (2018).

54. Suhane, S., Kanzaki, H., Arumugaswami, V., Murali, R. & Ramanujan, V. K. Mitochondrial NDUFS3 regulates the ROS-mediated onset of metabolic switch in transformed cells. Biol Open 2, 295–305 (2013).

55. Buzaglo-Azriel, L. et al. Loss of Muscle MTCH2 Increases Whole-Body Energy Utilization and Protects from Diet-Induced Obesity. Cell Rep 14, 1602–1610 (2016).

56. Ruggiero, A. et al. Loss of forebrain MTCH2 decreases mitochondria motility and calcium handling and impairs hippocampal-dependent cognitive functions. Sci Rep 7, 44401 (2017).

57. Bobba-Alves, N. et al. Cellular allostatic load is linked to increased energy expenditure and accelerated biological aging. Psychoneuroendocrinology 155, 106322 (2023).

58. Al-Zoubi, A. M. et al. Contrasting effects of IG20 and its splice isoforms, MADD and DENN-SV, on tumor necrosis factor alpha-induced apoptosis and activation of caspase-8 and -3. J Biol Chem 276, 47202–47211 (2001).

59. Del Villar, K. & Miller, C. A. Down-regulation of DENN/MADD, a TNF receptor binding protein, correlates with neuronal cell death in Alzheimer’s disease brain and hippocampal neurons. Proc Natl Acad Sci U S A 101, 4210–4215 (2004).

60. Ebstein, F. et al. PSMC3 proteasome subunit variants are associated with neurodevelopmental delay and type I interferon production. Sci Transl Med 15, eabo3189 (2023).

61. Na, D. et al. C1q/TNF-Related Protein 4 (C1QTNF4) Acts as an Adipokine That Ameliorates Diet-Induced Obesity by Improving Energy Metabolism and Alleviating Adipose Inflammation. Mediators Inflamm 2026, e7613074 (2026).

62. Feng, Y. et al. Widespread transposable element dysregulation in human aging brains with Alzheimer’s disease. Alzheimer’s & Dementia 20, 7495–7517 (2024).

63. Leng, K. et al. CRISPRi screens in human iPSC-derived astrocytes elucidate regulators of distinct inflammatory reactive states. Nat Neurosci 25, 1528–1542 (2022).

64. Frueh, B. C. et al. ‘Operator syndrome’: A unique constellation of medical and behavioral health-care needs of military special operation forces. Int J Psychiatry Med 55, 281–295 (2020).

65. Maes, M., Almulla, A. F., You, Z. & Zhang, Y. Neuroimmune, metabolic and oxidative stress pathways in major depressive disorder. Nat Rev Neurol 21, 473–489 (2025).

66. Irwin, M. R. Sleep and inflammation: partners in sickness and in health. Nat Rev Immunol 19, 702–715 (2019).

67. Ferrucci, L., Donega, S., Maier, A. B. & Kroemer, G. Encouraging a move toward precision geromedicine. Geromedicine 2, 202611 (2026).

68. Razay, G., Vreugdenhil, A. & Wilcock, G. Obesity, abdominal obesity and Alzheimer disease. Dement Geriatr Cogn Disord 22, 173–176 (2006).

69. Hughes, T. F., Borenstein, A. R., Schofield, E., Wu, Y. & Larson, E. B. Association between late-life body mass index and dementia: The Kame Project. Neurology 72, 1741–1746 (2009).

70. Zheng, C. et al. Shared genetic architecture between the two neurodegenerative diseases: Alzheimer’s disease and glaucoma. Front Aging Neurosci 14, 880576 (2022).

71. Hartman, S. et al. Genetic variation in TMEM106B alters microglial activation and cytokine responses in chronic traumatic encephalopathy. Acta Neuropathol 150, 54 (2025).

72. Folkman, S. Stress: Appraisal and Coping. in Encyclopedia of Behavioral Medicine 1913–1915 (Springer, New York, NY, 2013). doi:10.1007/978-1-4419-1005-9_215.

73. Gaylord-King, C. et al. A Multicenter Randomized Controlled Trial of Meditation and Health Education in the Prevention of Cardiometabolic Disease in Black Women. J Womens Health (Larchmt) 34, 1247–1256 (2025).

74. Loiselle, M. & Travis, F. Improving happiness, resilience, and self-efficacy while reducing stress for rural Lebanese women using the Transcendental Meditation practice: A randomized controlled trial. Womens Health (Lond) 22, 17455057261479602 (2026).

75. El-Farhan, N., Rees, D. A. & Evans, C. Measuring cortisol in serum, urine and saliva - are our assays good enough? Ann Clin Biochem 54, 308–322 (2017).

76. Bhattacharya, A. et al. Best practices for multi-ancestry, meta-analytic transcriptome-wide association studies: Lessons from the Global Biobank Meta-analysis Initiative. Cell Genom 2, 100180 (2022).

77. Wroblewski, T. H., Barr, P. B., Bigdeli, T. B. & Barthélemy, E. J. Allostatic load modifies neuropsychiatric risk following traumatic brain injury. 2026.06.21.26356173 Preprint at 10.64898/2026.06.21.26356173 (2026).

78. Gaziano, J. M. et al. Million Veteran Program: A mega-biobank to study genetic influences on health and disease. Journal of Clinical Epidemiology 70, 214–223 (2016).

79. Linnér, R. K. et al. Multivariate analysis of 1.5 million people identifies genetic associations with traits related to self-regulation and addiction. Nat Neurosci 24, 1367–1376 (2021).

80. Demange, P. A. et al. Investigating the genetic architecture of non-cognitive skills using GWAS-by-subtraction. Nat Genet 53, 35–44 (2021).

81. Leeuw, C. A. de, Mooij, J. M., Heskes, T. & Posthuma, D. MAGMA: Generalized Gene-Set Analysis of GWAS Data. PLOS Computational Biology 11, e1004219 (2015).

82. GTEx Consortium. The GTEx Consortium atlas of genetic regulatory effects across human tissues. Science 369, 1318–1330 (2020).

83. Subramanian, A. et al. Gene set enrichment analysis: A knowledge-based approach for interpreting genome-wide expression profiles. Proceedings of the National Academy of Sciences 102, 15545–15550 (2005).

84. Bulik-Sullivan, B. K. et al. LD Score regression distinguishes confounding from polygenicity in genome-wide association studies. Nat Genet 47, 291–295 (2015).

85. Ruan, Y. et al. Improving polygenic prediction in ancestrally diverse populations. Nat Genet 54, 573–580 (2022).

86. Ge, T. et al. Development and validation of a trans-ancestry polygenic risk score for type 2 diabetes in diverse populations. Genome Med 14, 70 (2022).

87. Purcell, S. et al. PLINK: a tool set for whole-genome association and population-based linkage analyses. Am J Hum Genet 81, 559–575 (2007).

88. Cronin, R. M. et al. Development of the Initial Surveys for the All of Us Research Program. Epidemiology 30, 597–608 (2019).

89. Rosseel, Y. lavaan: An R Package for Structural Equation Modeling. Journal of Statistical Software 48, 1–36 (2012).

90. Geronimus, A. T., Hicken, M., Keene, D. & Bound, J. “Weathering” and Age Patterns of Allostatic Load Scores Among Blacks and Whites in the United States. Am J Public Health 96, 826–833 (2006).

91. Chen, F. F., Sousa, K. H. & West, S. G. Teacher’s Corner: Testing Measurement Invariance of Second-Order Factor Models. Structural Equation Modeling: A Multidisciplinary Journal 12, 471–492 (2005).

92. Koleck, T. A. et al. User guide for Social Determinants of Health Survey data in the All of Us Research Program. J Am Med Inform Assoc 31, 3032–3041 (2024).

93. Beese, S., Abshire, D. A., DeJong, T. L. & Carbone, J. T. An evaluation of the *All of Us Research Program* database to examine cumulative stress. Journal of the American Medical Informatics Association ocae201 (2024) doi:10.1093/jamia/ocae201.

94. Tran, T. C. et al. PheWAS analysis on large-scale biobank data with PheTK. Bioinformatics 41, btae719 (2025).

95. Denny, J. C. et al. Systematic comparison of phenome-wide association study of electronic medical record data and genome-wide association study data. Nat Biotechnol 31, 1102–1110 (2013).

96. Wu, P. et al. Mapping ICD-10 and ICD-10-CM Codes to Phecodes: Workflow Development and Initial Evaluation. JMIR Med Inform 7, e14325 (2019).

97. Willer, C. J., Li, Y. & Abecasis, G. R. METAL: fast and efficient meta-analysis of genomewide association scans. Bioinformatics 26, 2190–2191 (2010).

