## Supplementary Fig. for "Genetically derived allostatic load index links brain-body regulation with accumulated physiological burden"

#### Table of Contents



- ALSI genomic SEM and multivariate GWAS ... 1
  - **Figure S1.** Multivariate GWAS of latent allostatic load susceptibility index (ALSI) for the European-ancestry-like (EUR) group. ... 1
  - **Figure S2.** Genetic correlations among leave-one-trait-out (LOTO) models for the European-ancestry-like (EUR) group. ... 2
  - **Figure S3.** Genetic correlations among the five traits included in the final AFR-like model. 3
  - **Figure S4.** Multivariate GWAS of latent ALSI factor for the African-ancestry-like (AFR) group. ... 4
  - **Figure S5.** Comparison of independently significant SNPs in EUR- and AFR-like groups. ... 5
- Biological annotation of the ALSI construct GWAS ... 6
  - **Figure S6.** TWAS of the ALSI construct across GTEx CNS tissues. ... 6
  - **Figure S7.** Top five enriched pathways for each of the central nervous system tissues. ... 7
- Associations between ALSI-PGS in All of Us ... 8
  - **Figure S8.** Cohen’s Perceived Stress Scale (PSS) and blood-based ALI. ... 8
  - **Figure S9.** Interaction effect of perceived stress and ALSI polygenic liability on measured ALI in AFR-like participants. ... 9
  - **Figure S10.** Phenome-wide association study (PheWAS) of ALSI PGS meta-analysis. ... 10
- Supplementary Notes ... 11
  - **Note A:** Genomic SEM model specification ... 11
  - **Note B:** BMI-independent genetic architecture of ALSI ... 12
    - **Figure S11.** GWAS-by-subtraction (GBS) model of ALSI conditioning on BMI. ... 12
  - **Note C:** Construction of blood-based allostatic load index (ALI) estimated in All of Us ... 13
    - **Figure S12.** Blood-based ALI indicator coverage and latent factor model. ... 14
- Supplementary References ... 15

#### ALSI genomic SEM and multivariate GWAS

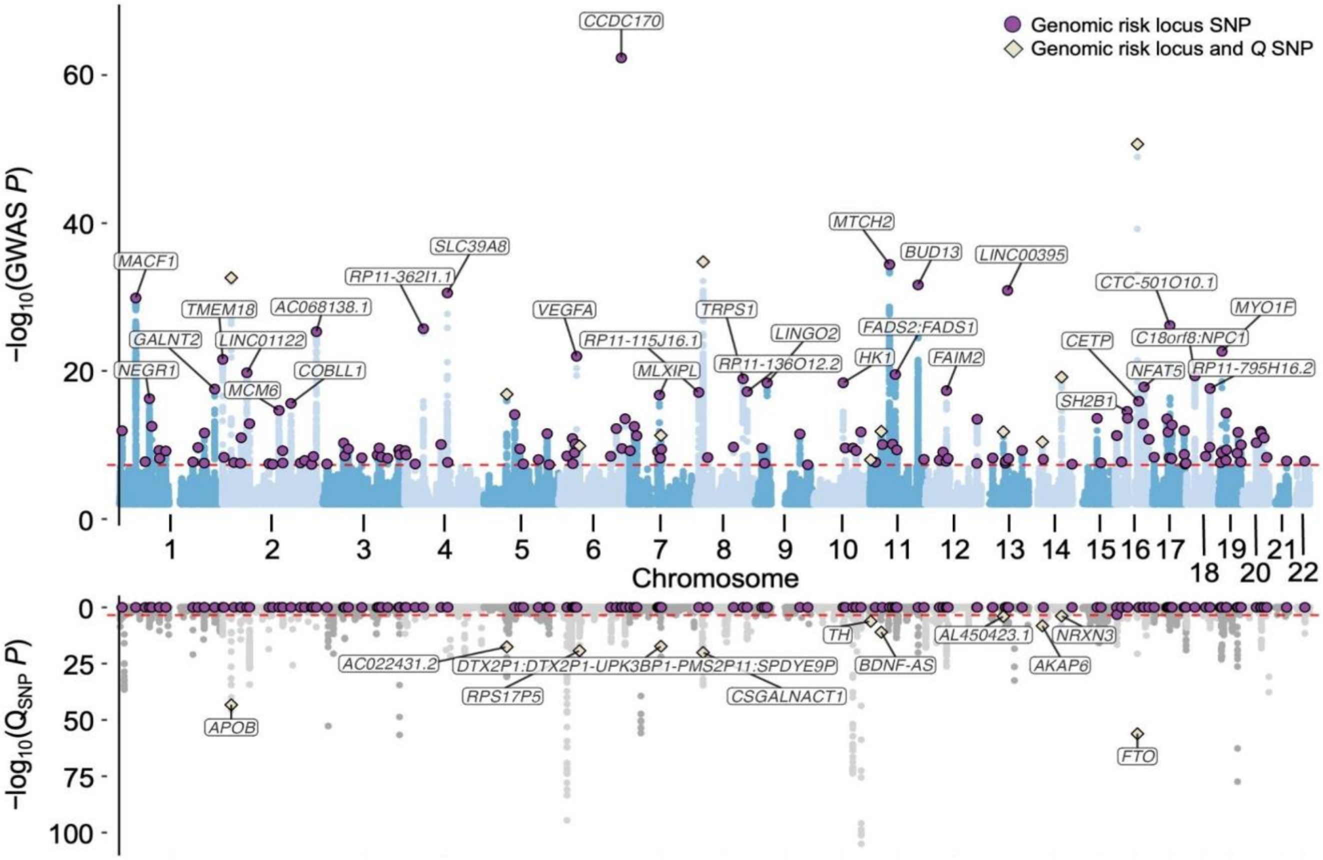


**Figure S1.** Multivariate GWAS of latent allostatic load susceptibility index (ALSI) for the European-ancestry-like (EUR) group.

Miami plot of GWAS estimates for ALSI common factor (top) as well as the $Q_{SNP}$ test for heterogeneity (bottom). Purple dots represent the lead SNPs for the 166 genomic risk loci demonstrating genome-wide significance ($p < 5×10^{-8}$). Tan diamonds represent the genomic risk loci that had one or more independently significant SNPs ($N = 830$) that demonstrated significant $Q_{SNP}$ heterogeneity at Bonferroni-corrected significance threshold ($p < 0.05/166$). Gene names representing the closest gene based on genomic location are displayed for the most significant genomic risk loci and all $Q_{SNP}$-significant loci.

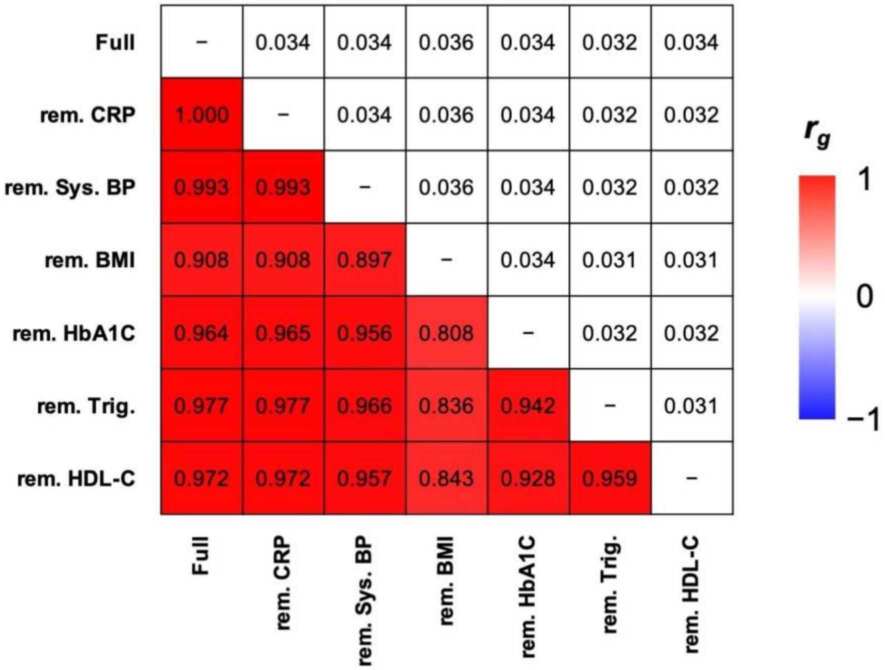

| | Full | rem. CRP | rem. Sys. BP | rem. BMI | rem. HbA1C | rem. Trig. | rem. HDL-C |
|---|---|---|---|---|---|---|---|
| **Full** | – | 0.034 | 0.034 | 0.036 | 0.034 | 0.032 | 0.034 |
| **rem. CRP** | 1.000 | – | 0.034 | 0.036 | 0.034 | 0.032 | 0.032 |
| **rem. Sys. BP** | 0.993 | 0.993 | – | 0.036 | 0.034 | 0.032 | 0.032 |
| **rem. BMI** | 0.908 | 0.908 | 0.897 | – | 0.034 | 0.031 | 0.031 |
| **rem. HbA1C** | 0.964 | 0.965 | 0.956 | 0.808 | – | 0.032 | 0.032 |
| **rem. Trig.** | 0.977 | 0.977 | 0.966 | 0.836 | 0.942 | – | 0.031 |
| **rem. HDL-C** | 0.972 | 0.972 | 0.957 | 0.843 | 0.928 | 0.959 | – |



**Figure S2.** Genetic correlations among leave-one-trait-out (LOTO) models for the European-ancestry-like (EUR) group.

Each of the LOTO Genomic SEM models iteratively excluded one trait and genetic correlations were estimated with LD Score regression. Pairwise genetic correlations ($r_g$) are displayed below the diagonal with corresponding standard errors above the diagonal.

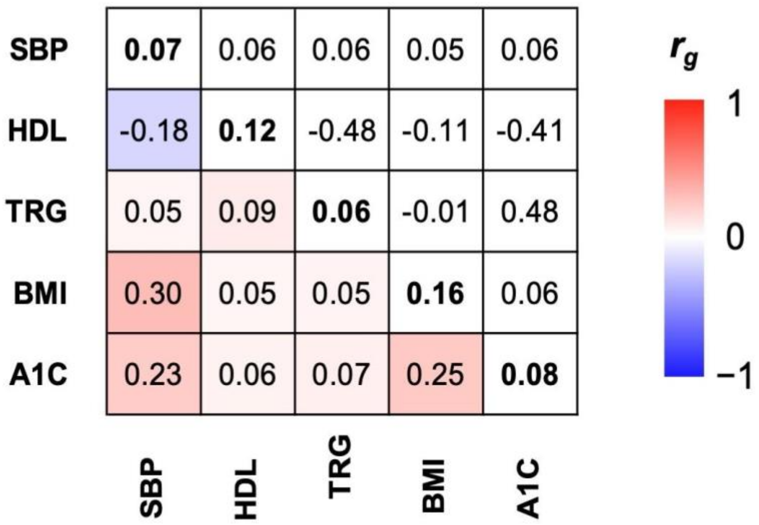


**Figure S3.** Genetic correlations among the five traits included in the final AFR-like model.

Pairwise genetic correlations ($r_g$) were estimated with LD Score regression and displayed below the diagonal; corresponding standard errors above the diagonal; and SNP-based heritability estimates ($h^2$) along the diagonal.

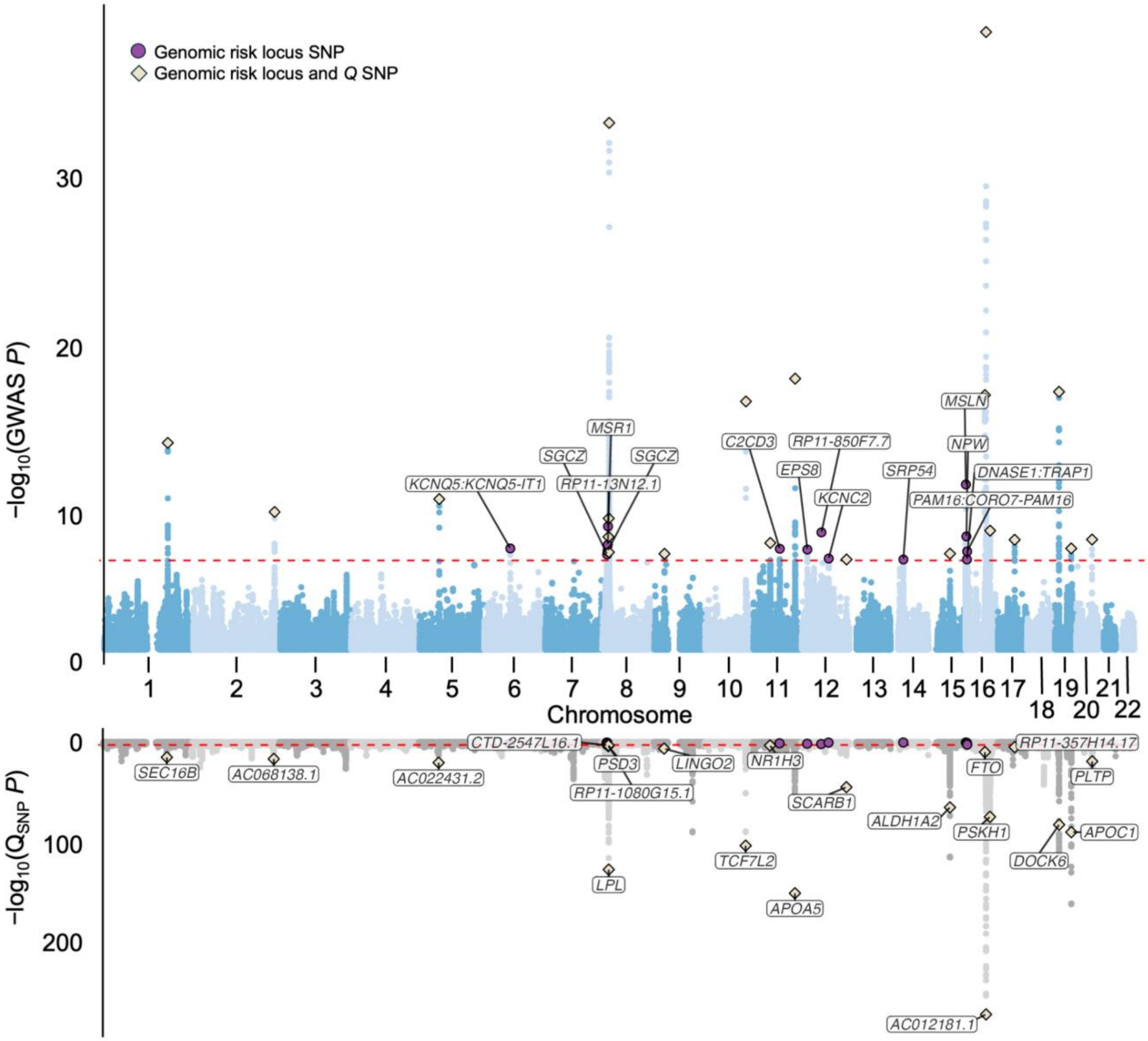


**Figure S4.** Multivariate GWAS of latent ALSI factor for the African-ancestry-like (AFR) group.

Multivariate GWAS of the AFR-like construct displayed as a Miami plot for the ALSI common factor (top) as well as the $Q_{SNP}$ test for heterogeneity (bottom). Purple dots represent the lead SNPs for the 34 genomic risk loci demonstrating genome-wide significance ($P < 5×10^{-8}$), which include a total of 123 independently significant SNPs. There were 20 genomic risk loci (58.8%; Bonferroni $Q_{SNP}$ $p < 0.05/34$) for which $Q_{SNP}$ heterogeneity testing identified component-specific heterogeneity, which are represented as tan diamonds. Gene names representing the closest gene based on genomic location are displayed for the most significant genomic risk loci and all $Q_{SNP}$-significant loci.

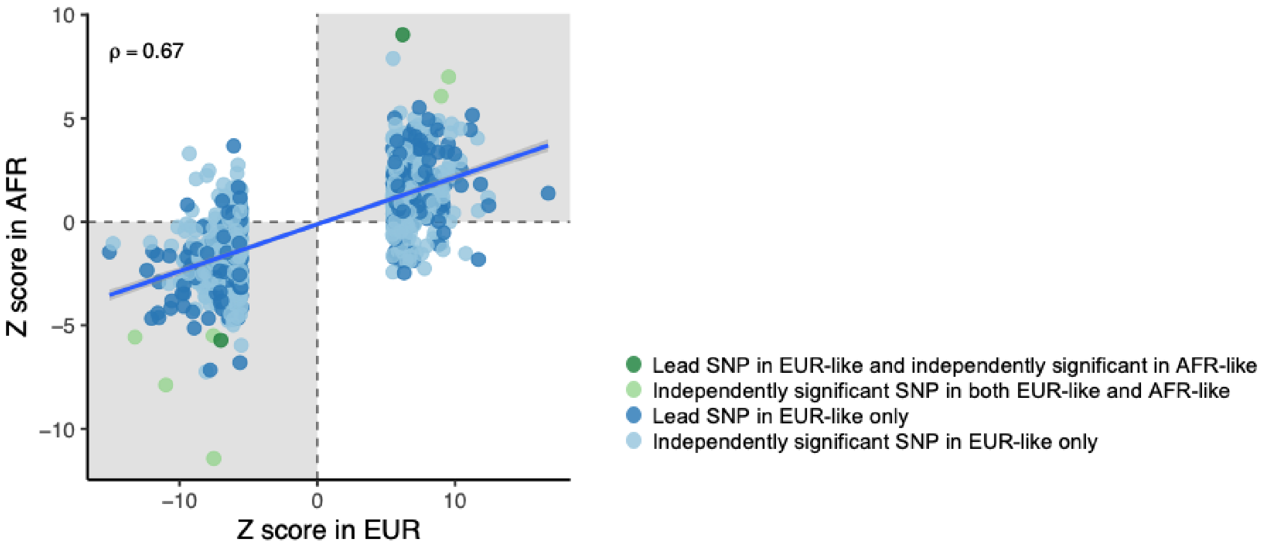


**Figure S5.** Comparison of independently significant SNPs in EUR- and AFR-like groups.

*Z* scores for the 830 independently significant SNPs identified in the EUR-like ALSI multivariate GWAS were compared with corresponding estimates from the AFR-like GWAS. Overall, 708 of 830 SNPs (85.3%) showed concordant directions of effect (Spearman $\rho = 0.67$, $p < 2.2 \times 10^{-16}$). There were eight independently significant SNPs from the EUR-like GWAS that were significant in the AFR-like GWAS. Of these, the two lead SNPs are associated with lipid metabolism: *rs12447924* (mapping to *CETP* promoter region on chr16) and *rs6065904* (mapping to *PLTP* locus on chr20). Dark green points denote EUR-like lead SNPs that were also independently significant in AFR-like analyses and light green points denote independently significant SNPs in both EUR-like and AFR-like analyses.

### Biological annotation of the ALSI construct GWAS

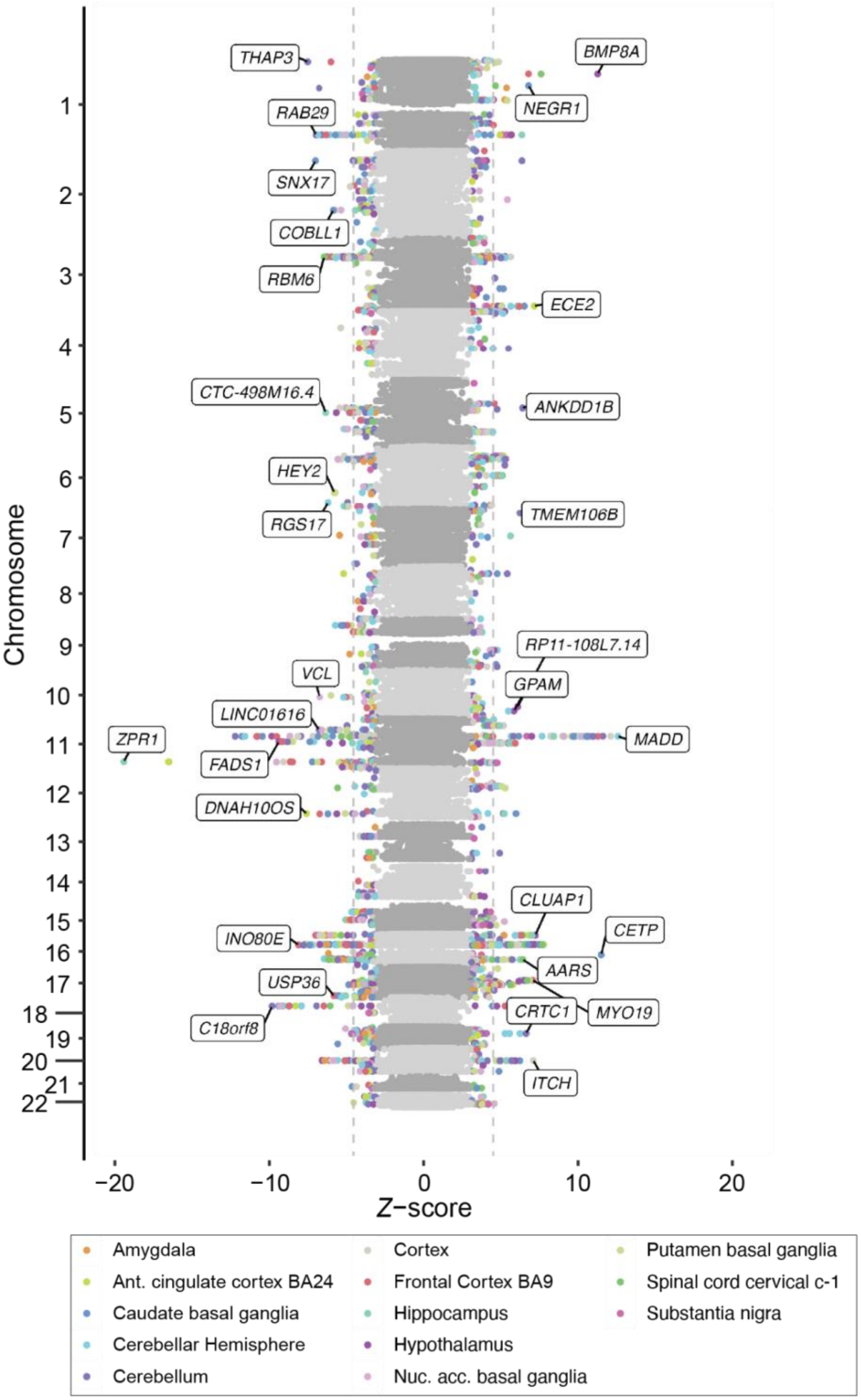



**Figure S6.** TWAS of the ALSI construct across GTEx CNS tissues.

Results displayed for 13 Genotype-Tissue Expression (GTEx; version 8) central nervous system tissues for the EUR-like model. Associations meeting the significant threshold (FDR $p < 0.05$) are colored according to GTEx tissue. Dashed vertical lines indicate $|Z| = 4.5$. Gene labels denote selection of FDR-significant gene associations prioritized by absolute $Z$ score and limiting annotation of nearby signals.

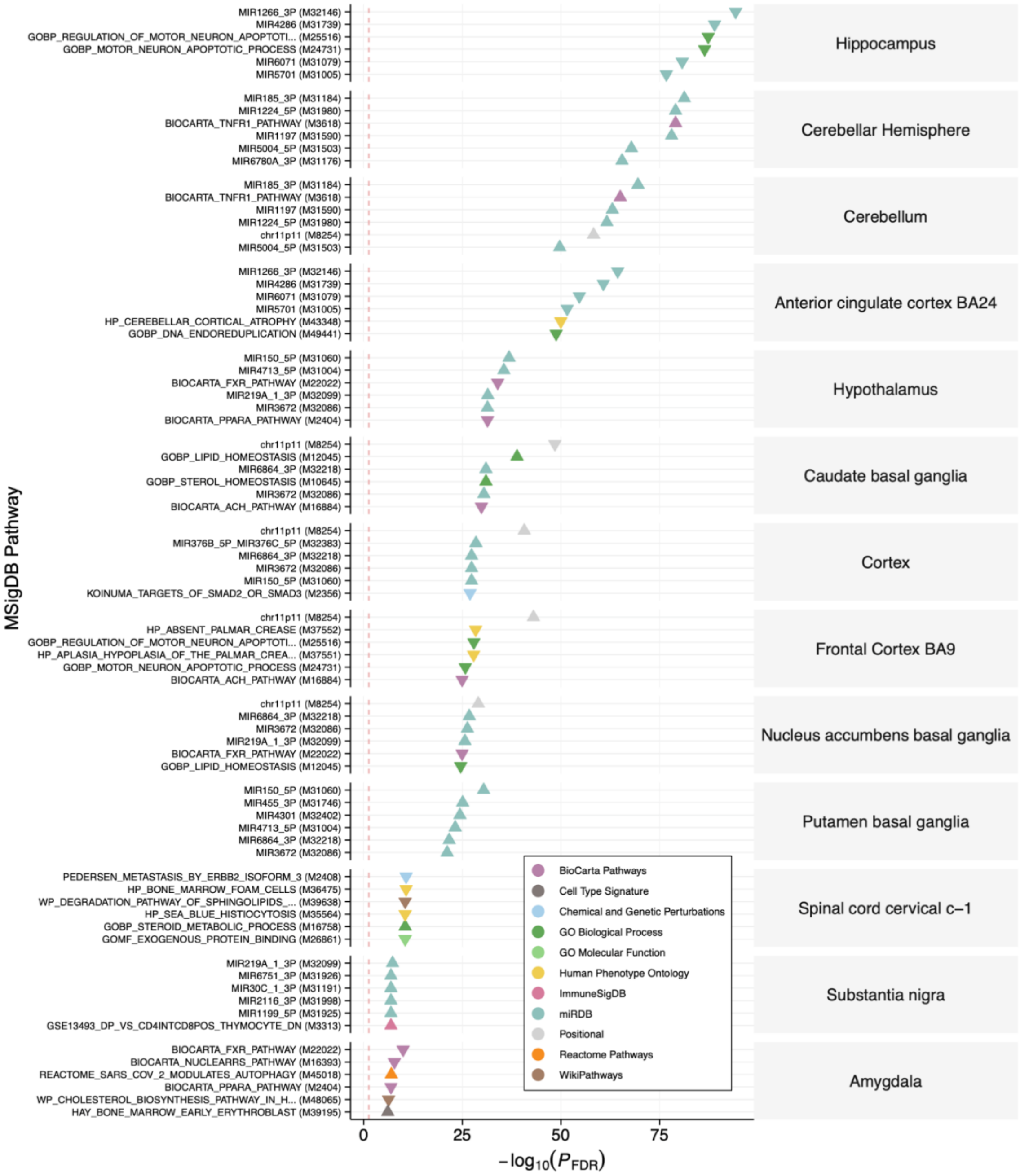


**Figure S7.** Top enriched pathways for each of the central nervous system tissues.

The six most significant pathways within each CNS tissue are shown based on JEPEGMIX3-P pathway analyses. Each point represents a tissue-specific pathway association, with point orientation indicating the direction of association. The color of each point denotes the MSigDB gene-set collection. The red dashed line indicates the significance threshold (FDR $p < 0.05$).

#### Associations between ALSI-PGS in All of Us

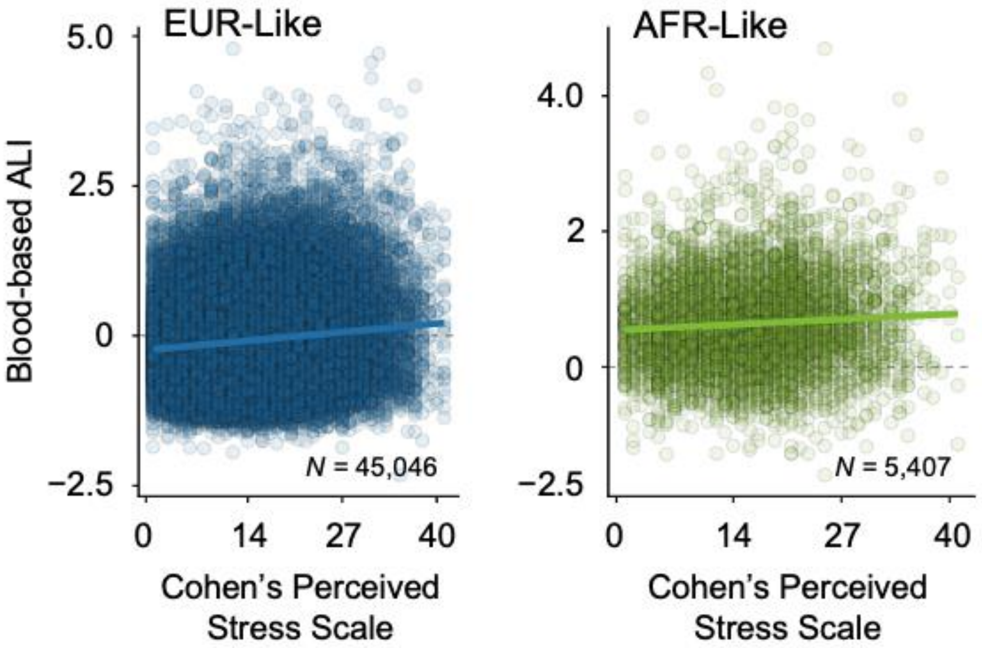


**Figure S8.** Cohen’s Perceived Stress Scale (PSS) and blood-based ALI.

PSS was associated with blood-based ALI in both EUR-like ($\beta = 0.015$, 95% CI 0.014-0.016, $p < 2.2 \times 10^{-16}$) and AFR-like ($\beta = 0.009$, 95% CI 0.006-0.011, $p = 2.3 \times 10^{-13}$) participants. Participants represent those in All of Us with available data.

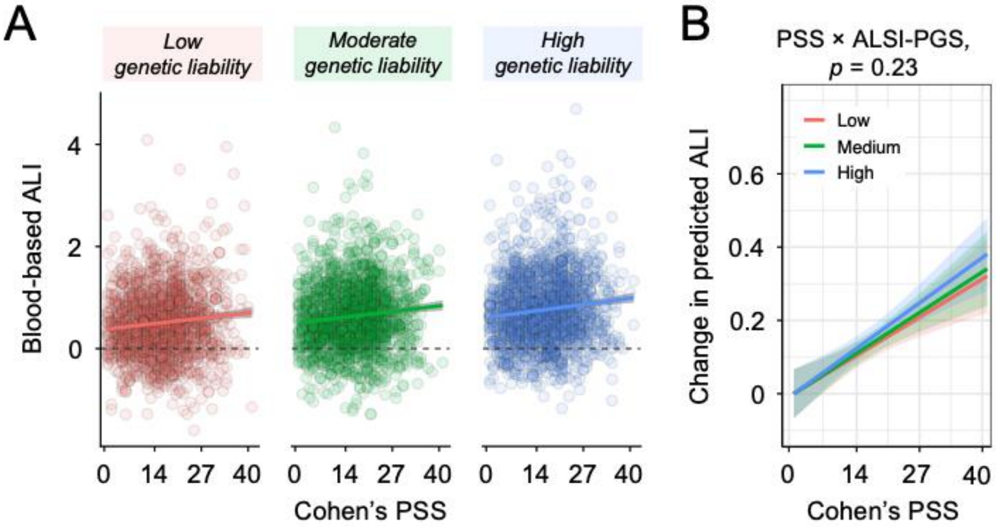


**Figure S9.** Interaction effect of perceived stress and ALSI polygenic liability on measured ALI in AFR-like participants.

**(A)** Association between Cohen’s Perceived Stress Scale (PSS) score and blood-based ALI across low, moderate, and high ALSI polygenic-liability groups in AFR-like participants in All of Us. **(B)** Change in model-predicted ALI across PSS scores for low, moderate, and high ALSI-PGS groups. Predicted values were expressed such that each trajectory represents the change in predicted ALI from baseline perceived stress (PSS = 0). Shaded regions indicate 95% confidence intervals. The reported $p$ value corresponds to the continuous PSS × ALSI-PGS interaction term ($\beta = 0.001$, 95% CI −0.001-0.003) in the primary model of blood-based ALI among AFR-like participants.

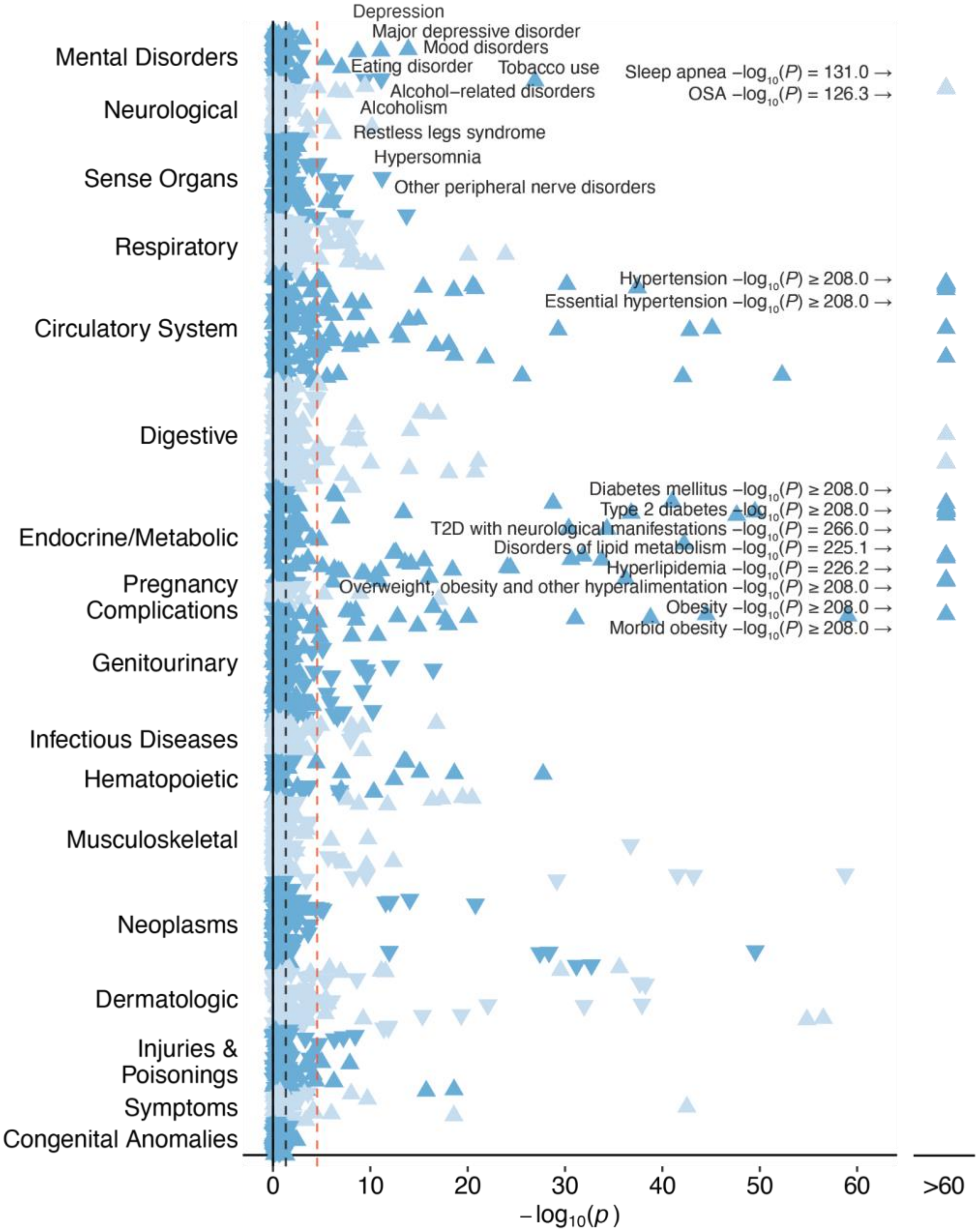


**Figure S10.** Phenome-wide association study (PheWAS) of ALSI PGS meta-analysis.

Results from the cross-ancestry meta-analysis of PheWAS performed using ALSI polygenic scores (PGS) derived from EUR-like and AFR-like participants in All of Us. Associations are stratified by phecode domain with direction of effect denoted by triangle orientation. The red dashed line indicates the Bonferroni-corrected significance threshold ($p < 0.05/1686$). Associations with $-\log_{10}(p \text{ value}) > 60$ are truncated and displayed at >60.

### Supplementary Notes

#### ***Note A:*** *Genomic SEM model specification*

To recapitulate the biomarker domains represented in our previously developed allostatic load index (ALI) derived from blood-based and anthropometric measures [1], the Allostatic Load Susceptibility Index (ALSI) common factor was initially specified using all seven biomarker traits: systolic blood pressure (SBP), diastolic blood pressure (DBP), high-density lipoprotein cholesterol (HDL), triglycerides (TRG), body mass index (BMI), hemoglobin A1c (A1C), and C-reactive protein (CRP). The seven-indicator model did not meet our pre-specified model-fit criteria ($\chi^2(14) = 393.51$; AIC = 421.51; CFI = 0.852; SRMR = 0.086), and a non-significant factor loading was observed for DBP (**Supplementary Table 3**). DBP was therefore removed and the model was re-estimated using the remaining six indicators for the final model. While CRP was observed to have SNP-based heritabilities (SNP-$h^2$) below traditional thresholds for inclusion [2] in gSEM constructs ($h^2 < 0.05$ or $\bar{\chi}^2 < 1.05$) across both ancestries (e.g., EUR-like $h^2 = 0.034$; $\chi^2 = 1.02$), this trait was retained in the EUR-like model to preserve representation of the inflammatory domain of allostatic load [3] and its inclusion did not compromise model fit. Conversely, in the AFR-like analysis, CRP demonstrated a substantially weaker signal ($h^2 = 0.012$; $h^2$ $Z = 0.55$) which contributed to model estimation instability, consistent with an underpowered trait. Therefore, the final AFR-like model included SBP, HDL, TRG, BMI, and A1C, with residual genetic covariances specified between HDL and TRG and between TRG and BMI. Finally, residual genetic covariance constraints were specified between HDL-TRG and TRG-BMI for both EUR-like and AFR-like models, consistent with the correlation among lipid markers and our blood-based ALI [1].

#### ***Note B:*** *BMI-independent genetic architecture of ALSI*

Given the established genetic relationships between BMI and neuropsychiatric traits, as well as the substantial contribution of BMI to the ALSI construct (factor loading $\beta = 0.60$; s.e. = 0.03), we sought to determine whether the shared genetic architecture between ALSI and external traits persisted after accounting for BMI-related genetic variation. We therefore performed a GWAS-by-subtraction (GBS) analysis [4] to derive a BMI-independent genetic component of ALSI.

We began with the ALSI LOTO-BMI model, in which BMI was excluded as an indicator from the ALSI construct. Despite omission of BMI from the measurement model, ALSI LOTO-BMI remained genetically correlated with BMI ($r_g = 0.43$, s.e. = 0.02; $p = 1.8 \times 10^{-69}$), indicating residual shared genetic architecture. GBS was implemented in GenomicSEM (version 0.0.5) using a Cholesky decomposition with two orthogonal latent factors (**Supplementary Fig. 11A**). The first latent factor (*BMI* factor) loaded on both BMI and ALSI LOTO-BMI and captured genetic variance shared between the two traits, while the second latent factor (*IND* factor) loaded only on ALSI LOTO-BMI and represented the residual ALSI component orthogonal to BMI. Latent factor variances were fixed to 1, the covariance between the two latent factors was fixed to 0, and residual variances of the observed traits were fixed to 0.

SNP effects on both latent components were estimated using the *userGWAS* function in GenomicSEM, as described for the primary multivariate GWAS. SNP associations with the *IND* factor defined the ALSI-GBS component, which was not significantly associated with BMI ($r_g = -0.01$, s.e. = 0.02; $p = 0.81$), while remaining genetically correlated with both the ALSI LOTO-BMI ($r_g = 0.90$, s.e. = 0.00; $p < 1.0 \times 10^{-69}$) and primary ALSI construct ($r_g = 0.65$, s.e. = 0.01; $p < 1.0 \times 10^{-69}$; **Supplementary Fig. 11B**). These results indicate that removal of BMI-shared genetic variation retained a substantial component of the broader ALSI genetic signal. Finally, genetic correlations with external phenotypes were re-estimated using ALSI-GBS to assess whether relationships observed with the primary ALSI construct persisted after subtracting genetic variance shared with BMI (main text **Fig. 4A**).

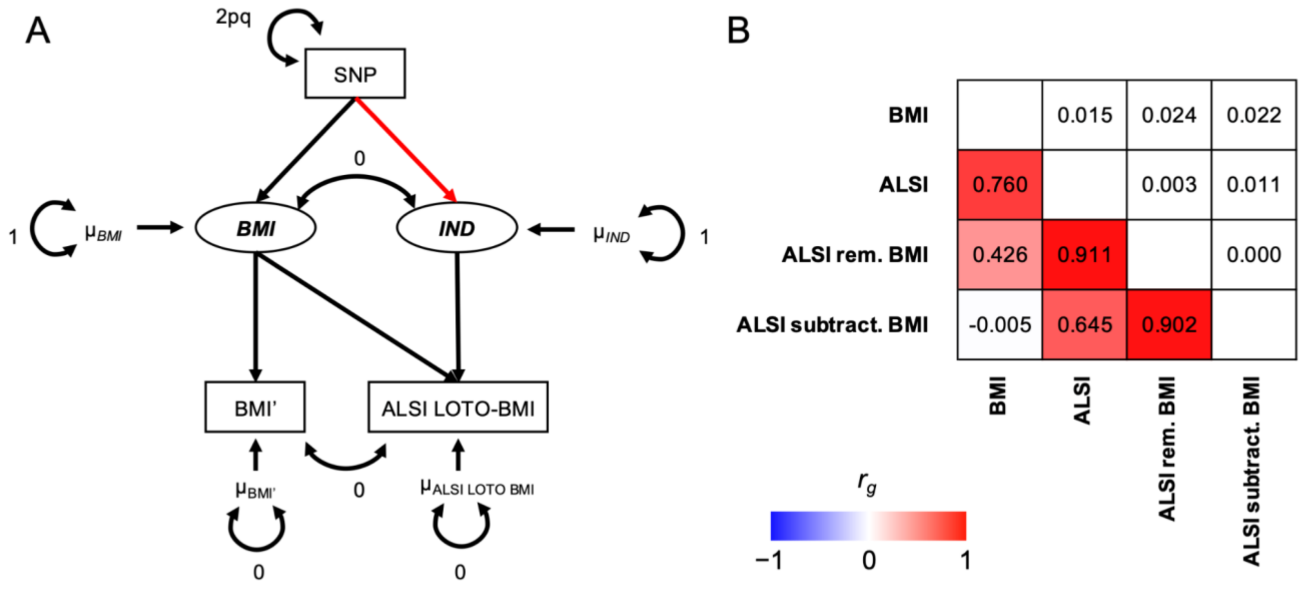


**Figure S11.** GWAS-by-subtraction (GBS) model of ALSI conditioning on BMI.

**(A)** GenomicSEM path diagram for GBS Cholesky model. The BMI factor (*BMI*) loads on both BMI and the leave-one-trait-out (LOTO) BMI ALSI construct, capturing genetic variance shared between the two summary statistics, whereas the BMI-independent factor (*IND*) loads only on ALSI LOTO-BMI and represents the residual ALSI component orthogonal to BMI. **(B)** Pairwise genetic correlations ($r_g$) among BMI, the primary EUR-like ALSI model, ALSI LOTO-BMI, and the BMI-subtracted GBS construct. Genetic correlations estimated by LD Score regression are shown below the diagonal, with corresponding standard errors above the diagonal.

#### ***Note C:*** *Construction of blood-based allostatic load index (ALI) estimated in All of Us*

The blood-based ALI was constructed based on established allostatic load frameworks [1,5,6] and biomarker availability in the All of Us (AoU) Research Program [7]. Biomarker values for systolic blood pressure (SBP), diastolic blood pressure (DBP), high-density lipoprotein cholesterol (HDL), triglycerides, body mass index (BMI), hemoglobin A1c (HbA1c), and C-reactive protein (CRP) were extracted using scripts adapted from the AoU *All by All: Curation of Lab Measurements Phenotypes* Workspace [8]. Non-interpretable or physiologically implausible values were removed, biomarker distributions were winsorized at 1%, and values were normalized to a 0-1 scale. For each participant, available measurements were averaged across the full observation period to reduce the influence of transient physiological fluctuations across individual measurements [9], producing a mean value per-biomarker, per-participant for ALI estimation.

ALI was estimated among participants with measurements available for all three physical indicators (SBP, DBP, and BMI) and at least one blood-based biomarker measurement ($N = 226,894$); this criterion preserved broad participant coverage while providing sufficient information for stable latent-factor estimation in the presence of incomplete blood-based biomarker data (**Supplementary Fig. 12A**). A single latent ALI factor was estimated using confirmatory factor analysis (CFA) implemented in *lavaan* (version 0.6.21) [10] with maximum likelihood estimation and robust standard errors; missing biomarker data were handled using full-information maximum likelihood (FIML). Model fit was evaluated using prespecified criteria of Comparative Fit Index (CFI) $> 0.95$, Root Mean Square Error of Approximation (RMSEA) $< 0.08$, and Standardized Root Mean Square Residual (SRMR) $< 0.08$ [11]. The resulting model demonstrated acceptable fit (CFI = 0.985; RMSEA = 0.039; and SRMR = 0.026) with residual covariances between blood pressure, lipid, and metabolic indicators (**Supplementary Fig. 12B**), reflecting shared physiological variation not captured by the latent factor alone. Standardized factor loadings broadly mirrored the ALSI gSEM construct, with the strongest loadings observed for BMI ($\beta = 0.62$), HbA1c ($\beta = 0.60$), triglycerides ($\beta = 0.50$), and an inverse loading for HDL ($\beta = -0.43$).

Given established variation in allostatic load across racial and ethnic groups [12], the ALI construct was evaluated for comparable measurement properties across non-Hispanic White ($n = 131,639$), non-Hispanic Black ($n = 34,744$), Hispanic ($n = 30,220$), and multiracial ($n = 14,369$) race-ethnicity groups [13] ($N = 210,972$). Measurement invariance was assessed using multi-group CFA [14] through sequential evaluation of configural, metric, and scalar models. Because of the large sample size, invariance was evaluated using changes in fit indices ($\Delta$CFI $< 0.01$ and $\Delta$RMSEA $< 0.015$) rather than the traditional $\chi^2$ statistic alone [15,16]. When changes in fit indices exceeded the prespecified cut-offs, partial measurement invariance was evaluated by iteratively releasing individual constraints. The final race-ethnicity model achieved partial scalar invariance after releasing intercept constraints for triglycerides, HDL, DBP and SBP, with changes in fit relative to the metric model meeting prespecified thresholds ($\Delta$CFI $= 0.008$; $\Delta$RMSEA $= -0.003$).

The analytical cohort was restricted to participants with genetically assigned ancestry most similar to European (EUR) or African (AFR) reference populations, available genetic data, and an ALI estimate requiring all three physical indicators and at least one blood-based measure (EUR-like, $N = 91,271$; AFR-like, $N = 28,050$).

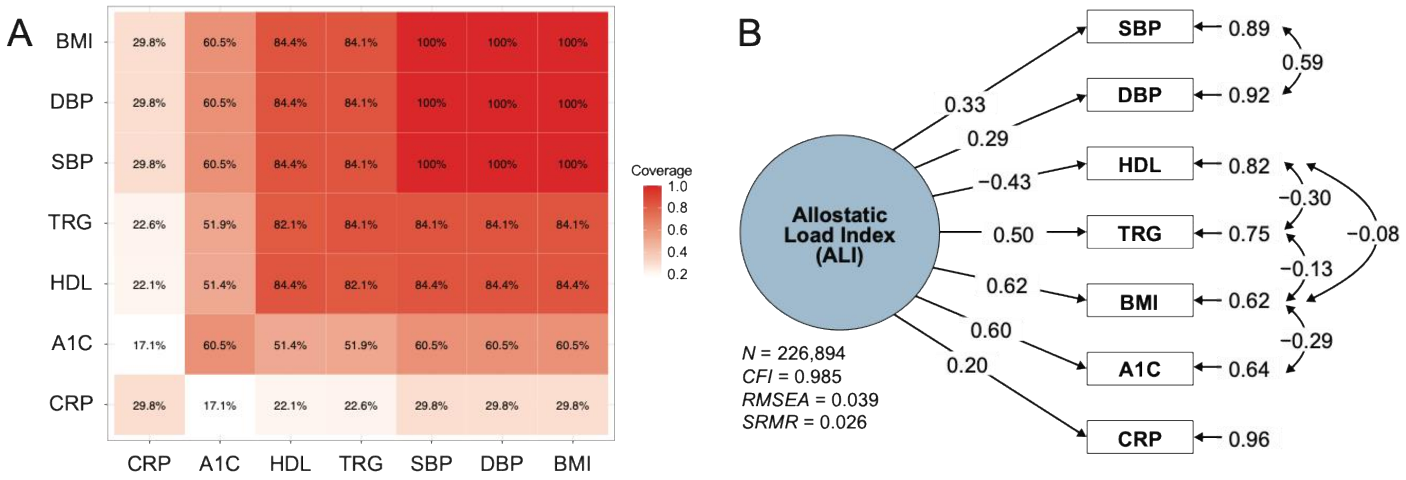



**Figure S12.** Blood-based ALI indicator coverage and latent factor model.

**(A)** Pairwise biomarker coverage among participants included in ALI estimation ($N$ = 226,894). Diagonal cells represent the proportion of participants with at least one measurement for each corresponding biomarker, while off-diagonal cells represent the proportion with jointly observed measurements for each biomarker pair. Participants were required to have measurements available for all three physical indicators (SBP, DBP, and BMI) and at least one blood-based biomarker measurement. **(B)** Path diagram of confirmatory factor analysis model used to estimate latent ALI construct. Standardized factor loadings are displayed for each biomarker, residual variances are shown to the right of each indicator, and curved arrows denote specified residual covariance constraints between selected indicators. The final model demonstrated acceptable fit (CFI > 0.95; RMSEA < 0.08; SRMR < 0.08). **Abbreviations:** CRP, C-reactive protein; A1C, hemoglobin A1c; HDL, high-density lipoprotein cholesterol; TRG, triglycerides; SBP, systolic blood pressure; DBP, diastolic blood pressure; and BMI, body mass index.

### Supplementary References


1. Wroblewski, T. H., Barr, P. B., Bigdeli, T. B. & Barthélemy, E. J. Allostatic load modifies neuropsychiatric risk following traumatic brain injury. 2026.06.21.26356173 Preprint at https://doi.org/10.64898/2026.06.21.26356173 (2026).

2. Bulik-Sullivan, B. K. *et al.* LD Score regression distinguishes confounding from polygenicity in genome-wide association studies. *Nat Genet* **47**, 291–295 (2015).

3. Coutinho-Lourenco, F., Pompeia, S., Alves, C. H. F., Swardfager, W. & Cogo-Moreira, H. A multi-measurement approach to investigate the concept of allostatic load. Preprint at https://doi.org/10.31234/osf.io/wmezy (2022).

4. Demange, P. A. *et al.* Investigating the genetic architecture of non-cognitive skills using GWAS-by-subtraction. *Nat Genet* **53**, 35–44 (2021).

5. Juster, R.-P., McEwen, B. S. & Lupien, S. J. Allostatic load biomarkers of chronic stress and impact on health and cognition. *Neuroscience & Biobehavioral Reviews* **35**, 2–16 (2010).

6. McCrory, C. *et al.* Towards a consensus definition of allostatic load: a multi-cohort, multi-system, multi-biomarker individual participant data (IPD) meta-analysis. *Psychoneuroendocrinology* **153**, 106117 (2023).

7. Beese, S., Abshire, D. A., DeJong, T. L. & Carbone, J. T. An evaluation of the *All of Us Research Program* database to examine cumulative stress. *Journal of the American Medical Informatics Association* ocae201 (2024) doi:10.1093/jamia/ocae201.

8. Featured Workspaces - All by All: Curation of lab measurements phenotypes. *All of Us User Support* https://support.researchallofus.org/hc/en-us/articles/360059633052-Featured-Workspaces (2026).

9. Lewington, S., Thomsen, T., Davidsen, M., Sherliker, P. & Clarke, R. Regression dilution bias in blood total and high-density lipoprotein cholesterol and blood pressure in the Glostrup and Framingham prospective studies. *J Cardiovasc Risk* **10**, 143–148 (2003).

10. Rosseel, Y. lavaan: An R Package for Structural Equation Modeling. *Journal of Statistical Software* **48**, 1–36 (2012).

11. Schermelleh-Engel, K., Moosbrugger, H. & Müller, H. Evaluating the Fit of Structural Equation Models: Tests of Significance and Descriptive Goodness-of-Fit Measures. *Methods of Psychological Research Online* **8**, 23–74 (2003).

12. Geronimus, A. T., Hicken, M., Keene, D. & Bound, J. “Weathering” and Age Patterns of Allostatic Load Scores Among Blacks and Whites in the United States. *Am J Public Health* **96**, 826–833 (2006).

13. Bureau, U. C. Updates to Race/Ethnicity Standards for Our Nation. *Census.gov* https://www.census.gov/about/our-research/race-ethnicity/standards-updates.html.

14. Chen, F. F., Sousa, K. H. & West, S. G. Teacher’s Corner: Testing Measurement Invariance of Second-Order Factor Models. *Structural Equation Modeling: A Multidisciplinary Journal* **12**, 471–492 (2005).

15. Cheung, G. W. & Rensvold, R. B. Evaluating Goodness-of-Fit Indexes for Testing Measurement Invariance. *Structural Equation Modeling: A Multidisciplinary Journal* **9**, 233–255 (2002).

16. Putnick, D. L. & Bornstein, M. H. Measurement invariance conventions and reporting: The state of the art and future directions for psychological research. *Developmental Review* **41**, 71–90 (2016).
